# Metabolite availability mediates immune regulation by sex hormones

**DOI:** 10.64898/2026.12.09.26368870

**Authors:** Ahmet Yalcinkaya, Fabian Sardh, Emma DeGrace, Anders Hagelin, Hedvig Mildner, Åsa Tivesten, Henrik Ryberg, Lluis Quintana-Murci, Per Dahlqvist, Jeanette Wahlberg, Magnus Isaksson, Marie Degerblad, Mats Holmberg, Petter Brodin, Darragh Duffy, Olle Kämpe, Nils Landegren

**Affiliations:** Department of Medical Biochemistry and Microbiology, Uppsala University, Uppsala, Sweden; Science for Life Laboratory (SciLifeLab), Uppsala University, Uppsala, Sweden; Center for Molecular Medicine, Department of Medicine, Karolinska Institutet, Solna, Sweden; ANOVA, Karolinska University Hospital, Stockholm, Sweden; Department of Medicine, Huddinge, Karolinska Institutet, Stockholm, Sweden; Wallenberg Laboratory for Cardiovascular and Metabolic Research, Department of Molecular and Clinical Medicine, University of Gothenburg, Gothenburg, Sweden; Department of Endocrinology, Sahlgrenska University Hospital, Gothenburg, Sweden; Department of Laboratory Medicine, Institute of Biomedicine, Sahlgrenska Academy, University of Gothenburg, Gothenburg, Sweden; Human Evolutionary Genetics Unit, Institut Pasteur, Université Paris Cité, Paris, France; Chair Human Genomics and Evolution, Collège de France, Paris, France; Department of Public Health and Clinical Medicine, Umeå University, Umeå, Sweden; Örebro University, School of Medical Sciences; Department of Medicine, Örebro University Hospital, Örebro, Sweden; Department of Medical Sciences, Uppsala University, Uppsala, Sweden; Department of Molecular Medicine and Surgery, Karolinska Institutet, Solna, Sweden; Department of Women’s and Children’s Health, Karolinska Institutet, Solna, Sweden; Department of Immunology and Inflammation, Imperial College London, London, UK; Translational Immunology Unit, Department of Immunology, Institut Pasteur, Université Paris Cité, Paris, France; Single Cell Biomarkers UTechS, Center for Translational Research, Institut Pasteur, Université Paris Cité, Paris, France; Department of Endocrinology, Metabolism and Diabetes, Karolinska University Hospital, Stockholm, Sweden

## Abstract

Females and males differ in their risk of immune-related diseases, but the impact of sex hormones and metabolism is not well understood. We characterized metabolic and immune recalibration during gender-affirming hormone therapy (GAHT) in a cohort of 20 trans men and 20 trans women throughout 12 months. GAHT induced early bidirectional recalibration of the metabolome, with 40% of sex-biased metabolites showing bias reversal. We identified 10 GAHT-sensitive immunometabolites cumulatively linked to 76 immune gene ontology biological process terms, while longitudinal blood transcriptomics revealed 123 GAHT-sensitive immune pathways. Changes in immune pathway scores were correlated with changes in immunometabolite levels. Applying the findings to a cisgender cohort, immunometabolites were found to be associated with immune pathway activity independently of hormones. We identified male-specific and androgen-driven links with NK cell function and sex-dependent links to adaptive immunity that were particularly associated with glutamine, leucine, and lysine abundance. These findings suggest that immunometabolites may contribute to the hormonal regulation of immune function.

## INTRODUCTION

Male and female immune systems differ in many ways in relation to genetic and hormonal properties ^1^. Although most differences are subtle when examined in isolation, the cumulative impacts are clinically significant. For instance, 60–80% of autoimmune diseases are diagnosed in females, while males suffer from greater infectious disease burden ^2,3^. Despite known roles for both genes and hormones in immune sex bias, the molecular bases of these differences and the isolated regulatory impacts of sex hormones and chromosomes are limitedly understood ^4–6^. Adding to the challenge, sex hormones also alter metabolism ^7–12^. These include shifts in metabolites known to influence immune functions (ie, immunometabolites), such as bioactive lipids, amino acids, and products of cellular energy metabolism ^13^. Exploration of these compounds as potential mediators of the sex hormone-immune function axis can improve our understanding of sex biases in immunity^7,13,14^.

Investigation of the immune and metabolic impacts of sex hormones is challenging due to the complexity of human immunity, the multiple biological factors underlying sex differences, and the vastness of the metabolic landscape ^15^. Gender-affirming hormone therapy (GAHT) is the administration of sex hormones to transgender individuals who seek to align their secondary sex characteristics with their gender identity, thereby affirming gender expression and improving quality of life in various aspects. It also facilitates the study of how the immune systems of transgender individuals evolve under sex hormone treatment, which can serve as a means to isolate the effects of sex hormones on immune functioning without the confounding influences of sex chromosomes and other biological factors ^14,16,17^. In the present study, we aimed to investigate and link metabolic and immune recalibration throughout the first year of feminizing and masculinizing GAHT administered to trans women (TW; assigned male sex at birth, trans feminine) and trans men (TM; assigned female sex at birth, trans masculine), as well as exploring the implications of these findings in cisgender individuals.

## RESULTS

### Hormonal realignment, metabolomics and disease signatures in the GAHT cohort

A total of 20 TW and 20 TM of similar age and BMI at baseline were enrolled (**Figure 1A**) and followed for 12 months (**Figure 1B**). Both types of GAHT largely achieved the intended hormonal re-alignment. TW experienced depletion of testosterone and dihydrotestosterone (DHT) by 3 months in addition to increases in estradiol and estrone. TM showed significant increases in testosterone and DHT, but relatively limited declines in estradiol (p=0.040) and estrone (p=0.076) (**Figure 1C**; **Extended Data Table 1**). Hemoglobin showed a sex bias reversal by 12 months and TM experienced a significant BMI gain (p=0.003) throughout follow-up (**Table 1**).

**Figure 1.**
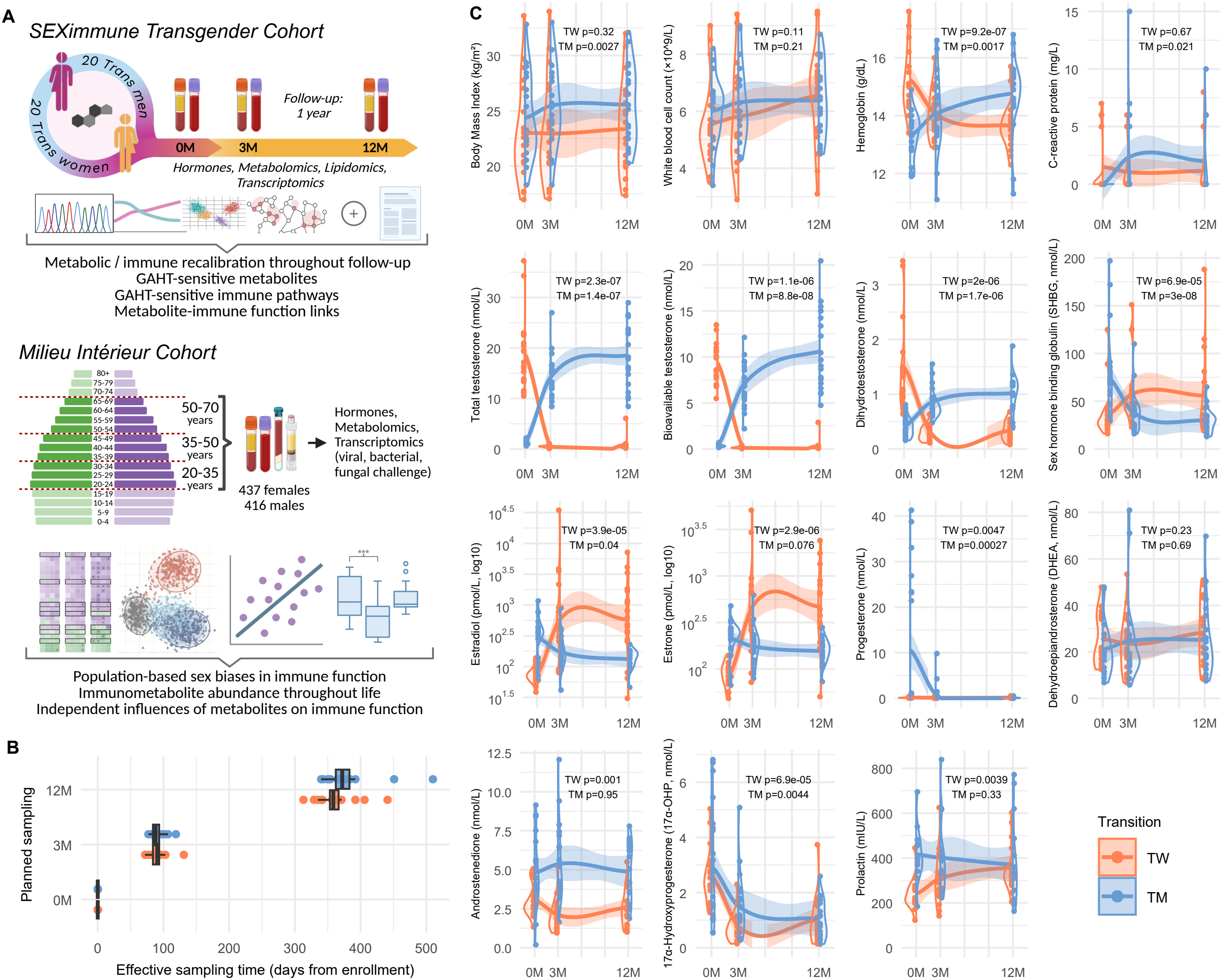
Study design, sampling time points, and longitudinal changes in hormones and follow-up measurements. (A) Study design including the transgender (SEXimmune; n=40: 20 TW, 20TM) and cisgender (Milieu Intérieur–MI, n=853 after exclusion for chronic disease and medication use) cohorts and the main analyses performed in each (GAHT: gender-affirming hormone therapy, TW: trans women, TM: trans men). (B) Planned versus effective sampling times. Boxplots show the distribution of actual sampling intervals (days from enrollment) at 3- and 12-month sampling by transition group. (C) Longitudinal trends in trans men and trans women regarding follow-up measurements and sex hormones. Split-violin scatterplots with trendlines (LOESS smoothing) showing within-group trajectories from baseline to 12 months (n=20 for each at each visit, complete counts in supplementary). The p values are from Friedman tests for longitudinal change within each transition group. Y-axes are truncated for body mass index (BMI), white blood cell count (WBC), and hemoglobin to improve discriminatory resolution. Estradiol and estrone are displayed on a log10 scale to improve clarity.

**Table 1.**
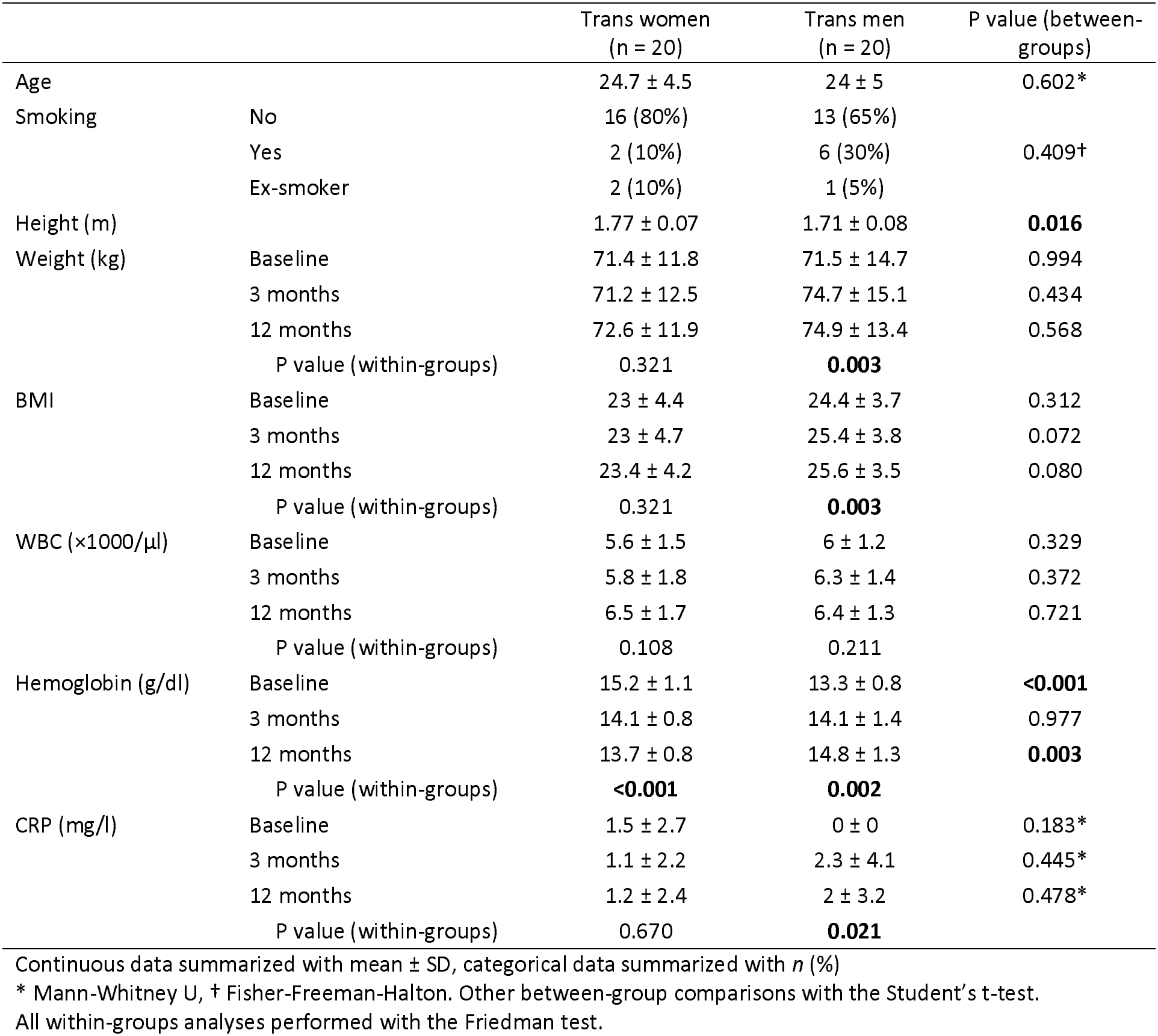
Summary of characteristics throughout treatment.

|  |  | Trans women<br>(n = 20) | Trans men<br>(n = 20) | P value (between-groups) |
|---|---|---|---|---|
| Age |  | 24.7 ± 4.5 | 24 ± 5 | 0.602* |
| Smoking | No | 16 (80%) | 13 (65%) |  |
|  | Yes | 2 (10%) | 6 (30%) | 0.409† |
|  | Ex-smoker | 2 (10%) | 1 (5%) |  |
| Height (m) |  | 1.77 ± 0.07 | 1.71 ± 0.08 | **0.016** |
| Weight (kg) | Baseline | 71.4 ± 11.8 | 71.5 ± 14.7 | 0.994 |
|  | 3 months | 71.2 ± 12.5 | 74.7 ± 15.1 | 0.434 |
|  | 12 months | 72.6 ± 11.9 | 74.9 ± 13.4 | 0.568 |
|  | P value (within-groups) | 0.321 | **0.003** |  |
| BMI | Baseline | 23 ± 4.4 | 24.4 ± 3.7 | 0.312 |
|  | 3 months | 23 ± 4.7 | 25.4 ± 3.8 | 0.072 |
|  | 12 months | 23.4 ± 4.2 | 25.6 ± 3.5 | 0.080 |
|  | P value (within-groups) | 0.321 | **0.003** |  |
| WBC (×1000/µl) | Baseline | 5.6 ± 1.5 | 6 ± 1.2 | 0.329 |
|  | 3 months | 5.8 ± 1.8 | 6.3 ± 1.4 | 0.372 |
|  | 12 months | 6.5 ± 1.7 | 6.4 ± 1.3 | 0.721 |
|  | P value (within-groups) | 0.108 | 0.211 |  |
| Hemoglobin (g/dl) | Baseline | 15.2 ± 1.1 | 13.3 ± 0.8 | **<0.001** |
|  | 3 months | 14.1 ± 0.8 | 14.1 ± 1.4 | 0.977 |
|  | 12 months | 13.7 ± 0.8 | 14.8 ± 1.3 | **0.003** |
|  | P value (within-groups) | **<0.001** | **0.002** |  |
| CRP (mg/l) | Baseline | 1.5 ± 2.7 | 0 ± 0 | 0.183* |
|  | 3 months | 1.1 ± 2.2 | 2.3 ± 4.1 | 0.445* |
|  | 12 months | 1.2 ± 2.4 | 2 ± 3.2 | 0.478* |
|  | P value (within-groups) | 0.670 | **0.021** |  |

Continuous data summarized with mean ± SD, categorical data summarized with *n* (%)
\* Mann-Whitney U, † Fisher-Freeman-Halton. Other between-group comparisons with the Student’s t-test.
All within-groups analyses performed with the Friedman test.

Quantitative metabolite set enrichment analysis (QSEA) comparing baseline to 12-month data in both groups revealed that TW experienced four high-magnitude changes in metabolite pathways, including sulfate/sulfite metabolism as well as anticipated changes in steroid hormones. TM had eight significant pathway alterations after 12 months of GAHT, with notable changes in estrone metabolism and sulfate/sulfite metabolism; however, none survived false discovery rate (FDR) correction (**Figure 2A**). There were two significantly-enriched disease signatures for TW at 5% FDR (X-linked ichthyosis and obesity; q<0.05); while TM had 28 enriched signatures, but none survived correction (**Figure 2B**, **Extended Data Table 2**).

**Figure 2.**
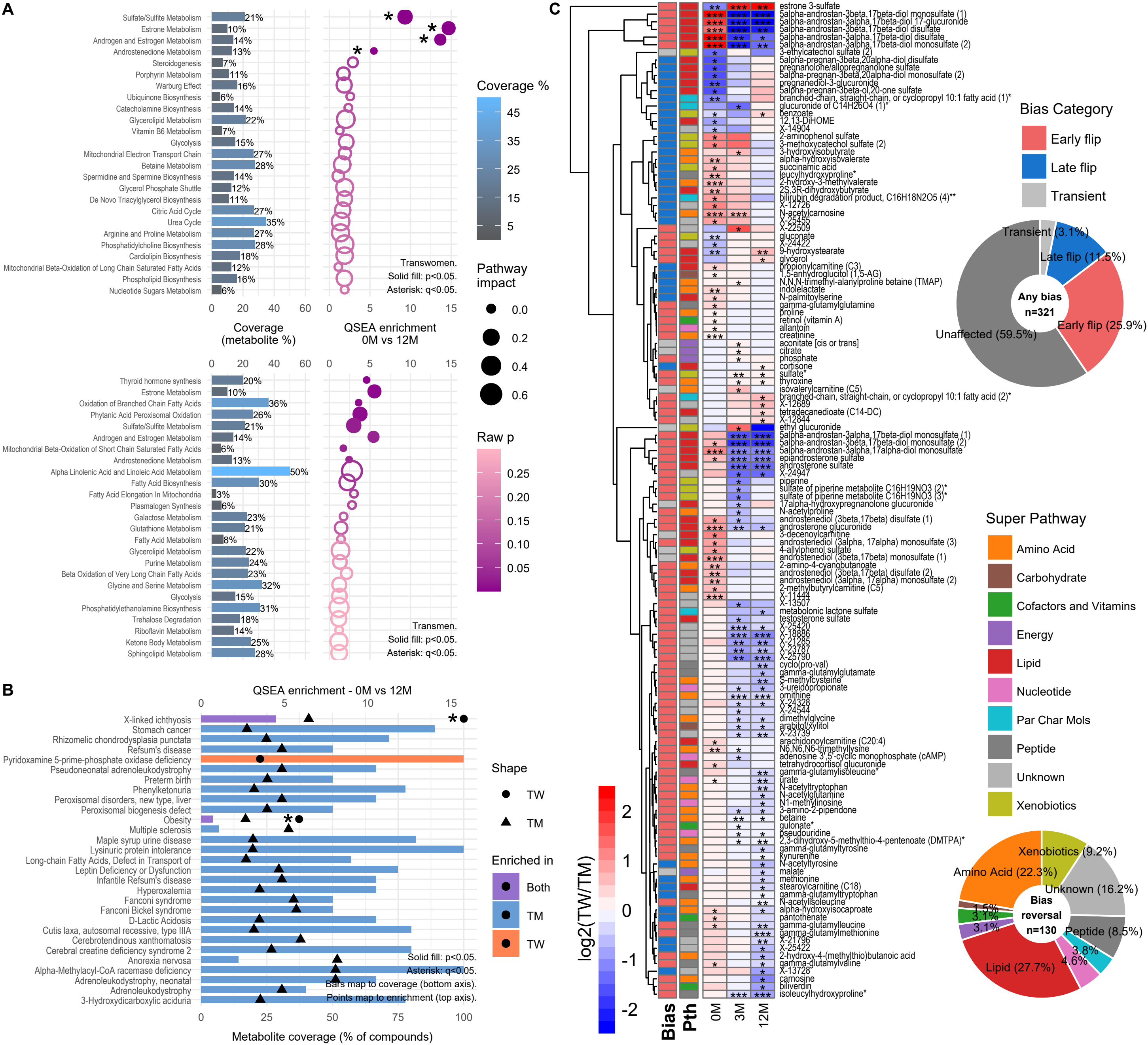
Metabolomics analyses and identification of metabolites demonstrating sex-bias reversal during GAHT. (A) Metabolomics employing quantitative metabolite set enrichment analysis (QSEA; n = 20 TW and 20 TM, each sampled at 0, 3 and 12 months; 120 samples). The top 25 pathways are ordered according to raw p values from pathway analysis (top: trans women, bottom: trans men). Within each panel, the bar plots define metabolite coverage. The dot plot shows QSEA enrichment (maps to the X axis) and pathway impact (maps to size). Solid fills indicate raw p < 0.05. Asterisks mark metabolite sets that retained significance following BH correction (q < 0.05). (B) QSEA results for disease-related metabolite sets (disease signatures) combined for both transition groups. Metabolite coverage (bars) maps to the bottom X axis while enrichment maps to the top X axis. Bar color encodes the transition group in which the disease set was enriched (TW, TM or both). Asterisks indicate significance following BH correction (q < 0.05). (C) Hierarchically-clustered metabolites with sex bias reversal. Heatmap visualizes the log2-transformed ratio of group means (log2[TW/TM]) for each metabolite at each time point (red: higher in TW; blue: higher in TM). Asterisks used to summarize statistical comparison within each time point (n=20; ***: p < 0.001, **: p < 0.01, *: p < 0.05). Metabolites have been annotated for bias reversal categories (Bias: early flip, late flip, or transient) and super pathway categories (Pth). The top pie chart summarizes the proportional distribution of bias classification among metabolites that showed any group bias, including those with bias reversal (early, late, transient) and without bias reversal (unaffected) throughout follow-up. The lower pie chart summarizes the Super Pathway composition of all metabolites showing bias reversal throughout follow-up (n=130).

A total of 321 metabolites showed significant differences between the TM and TW groups at any time point. The baseline sex bias was sustained throughout GAHT in 191 (59.5%); whereas, bias reversal was observed in 130 (40.5%). Among these bias reversals, 83 (63.8%) occurred early by 3 months, 37 (28.5%) occurred late by 12 months, and 10 (7.7%) were transient. Bias-reversing metabolites mostly included amino acids (22.3%), lipids (27.7%), and to a lesser extent, peptides (8.5%) (**Figure 2C**). Notably, sex bias reversals showed that most compounds increased in TM relative to TW (**Extended Data Table 2**).

### Longitudinal metabolic recalibration throughout GAHT

Follow-up measurements and metabolomics output were analyzed via multi-level partial least squares discriminant analysis (PLS-DA; feature n=1171). TW experienced a primary metabolic shift along Comp#2 and partially along Comp#1, while TM demonstrated a shift almost entirely along Comp#1. Individual plot distributions at 12 months indicated partial convergence to the affirmed sex. Multifactor variance partitioning showed that the transition × visit interaction accounted for the majority of variance on Comp#1 (partial eta-squared; pη^2^=78%) and a substantial fraction on Comp#2 (pη^2^=35%). Per-subject displacement showed that TM experienced a progressive positive shift along Comp#1 by 3 months (+13.76) and 12 months (+22.96), while TW completed their smaller shift in the reverse direction by 3 months (-10.07, p=1.45×10^-11^) (**Figure 3A**). To assess whether this difference was associated with the magnitudes of change, we compared delta displacement values and found that TM and TW experienced similar levels of metabolic recalibration at 3 (p=0.056) and 12 months (p=0.21) (**Extended Data Table 3**).

**Figure 3.**
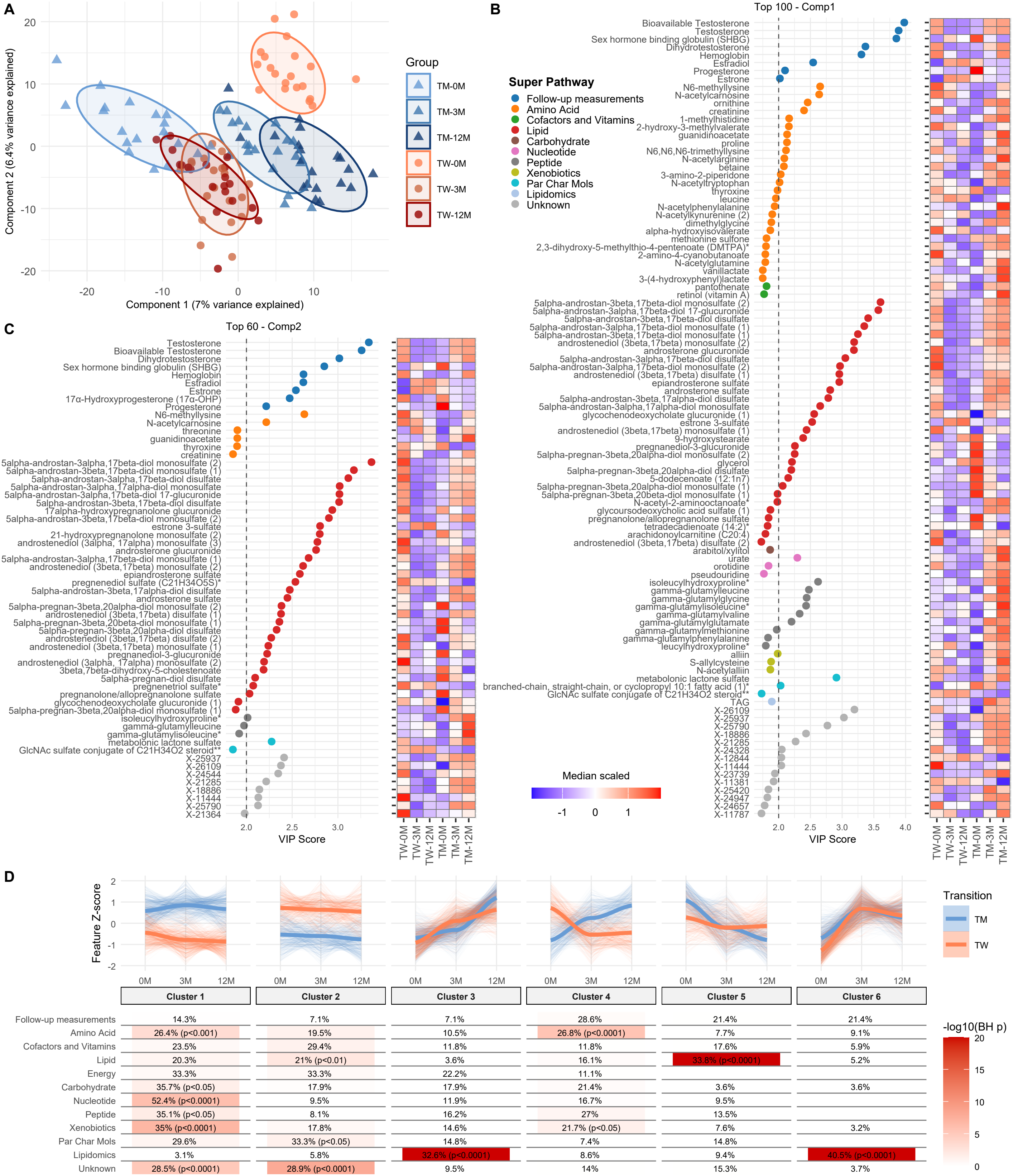
Multilevel PLS-DA and trajectory clustering to reveal metabolic recalibration in trans men and trans women throughout the first year of GAHT (A) Score plot of Components 1 and 2 from multilevel PLS-DA on 1171 features (14 clinical and hormonal measurements, 1143 metabolites, 14 lipid class totals) (n=120). The multilevel PLS-DA approach was utilized to remove between-subject variability, and therefore, the results reflect within-subject longitudinal changes induced by GAHT. Ellipses depict 80% confidence regions under a multivariate t-distribution assumption. Trans women show negative shifts predominantly along Component 2 with early stabilization (overlapping 3- and 12-month distributions), while trans men show a shift almost exclusive to Component 1, progressing positively throughout follow-up. (B and C) VIP analysis and group-wise abundance heatmaps for leading variables in Components 1 and 2 (top 100 and top 60 features, respectively). Features are grouped by Metabolon Super Pathway annotation and ranked within pathway by descending VIP. The dashed vertical lines mark a VIP threshold of 2.0. The adjacent heatmap shows the median-scaled abundance of each feature in the six groups. (D) Mfuzz fuzzy c-means trajectory-shape clustering of 1956 features (group medians of 20 individuals per transition at each visit). The clustering input was based on an initial set of 2064 features (14 follow-up measures, 1144 metabolites, 14 lipidomics classes, and 893 lipidomics species). We excluded 108 of these features due to non-finite or zero-variance medians. For each retained feature, the median value within each transition × visit combination was Z-scored prior to clustering to focus the analysis on trajectory shape. The fuzzifier m was estimated empirically as 1.75 and the number of clusters (K = 6) was selected from the Dmin curve elbow (cluster redundancy at K > 6). Top: standardized trajectories of all features within each cluster (thin lines, opacity scaled by fuzzy membership confidence). The overlay trendline and ribbon are from LOESS-smoothed group values (99% confidence ribbon). Bottom: Super Pathway enrichment per cluster computed by one-sided Fisher’s exact tests against the full clustered feature pool. Labels show the percentage of each Super Pathway’s features assigned to the cluster, followed by the BH-corrected (within-cluster) significance value (q).

Testosterone and sex hormone binding globulin (SHBG) were the leading variables with the highest VIP scores for Comp#1, followed by DHT and hemoglobin levels, with weaker contributions from estradiol and estrone. Comp#1 captured almost all super pathway groups, with the amino acid, lipid, and peptide pathways leading (**Figure 3B**). Comp#2 was dominated by metabolomics-based lipids (**Figure 3C**). The top-ranking discriminatory amino acids in Comp#1 were N6-methyllysine, N-acetylcarnosine, ornithine, and creatinine. The top half of the metabolomics-based lipids in Comp#1 were steroids with an androstane core (sulfate or glucuronide derivatives) while the bottom half were pregnane steroids (**Figure 3B**). The majority of discriminatory peptides showed an increasing trend among TM, while the trajectories were metabolite-specific in TW (**Figure 3B and 3C**). Triacylglycerols (TAGs) was the only lipid class that was among the top hits for either component, showing a modest decline in TW and an increase in TM (**Extended Data Table 3**).

A second PLS-DA analysis including all lipidomics species (total n=2157 features) revealed that lipidomics features had limited discriminatory capacity. The TAG class and several TAG species containing stearic acid (fatty acid–FA18:0), linoleic acid (FA18:2), and linolenic acid (FA18:3) were the leading lipidomics discriminators on Comp#1. LCER was the only lipidomics class in the top 60 hits of Comp#2 (**Extended Data Figure 1**). We also performed a third PLS-DA analysis on the metabolomics feature set excluding all hormones and steroid-related compounds. This model reproduced the trajectories of both transition groups (transition × visit interaction, pη^2^=60% on Comp#1 and 48% on Comp#2), indicating that the metabolic recalibration was not driven by steroid features alone (**Extended Data Figure 2**).

### Clustering of metabolite trajectories throughout GAHT

Trajectory clustering of 1956 features (14 follow-up measures and hormones, 1101 metabolites, 841 lipid species) identified six biologically interpretable clusters (**Figure 3D**). Cluster 1 represented features maintaining higher levels in TM than in TW, enriched for amino acids (q=5.3×10^-4^), carbohydrates (q=0.028), nucleotides (q=8.7×10^-7^), peptides (q=0.015), xenobiotics (q=1.5×10^-7^), and unknowns (q=7.0×10^-6^). Cluster 2 represented features that were persistently lower in TM than in TW and was enriched for metabolomics-based lipid features (q=0.005) and partially characterized molecules (q=0.048). Features showing increases in both TM and TW were captured by cluster 3 (progressive) and cluster 6 (early), both of which were dominated by lipidomics features. Cluster 4 represented early sex-bias reversal, with levels declining in TW but increasing in TM. It was enriched significantly for amino acids (q=2.4×10^-6^) and xenobiotics (q=0.041). Cluster 5 represented the opposite direction of sex bias reversal and was enriched for metabolomics-based lipid features (q=5.2×10^-22^) (**Extended Data Table 3**).

### Immunometabolites and GAHT-sensitive pathways in transgender individuals

We identified features that demonstrated significantly different longitudinal trends in the TM and TW groups (**Extended Data Figure 3 and 4**). The HMDB IDs of all metabolites showing significance were matched with the immunometabolites reported by Maas and colleagues ^13^, revealing 10 GAHT-sensitive immunometabolites: cyclic AMP (cAMP), citrate, glutamine, glycerol, leucine, lysine, ornithine, proline, sulfate, and thyroxine. Opposing shifts were observed for ornithine, proline, sulfate, cAMP (transient), and citrate (transient). Changes in glycerol, leucine, thyroxine and glutamine were largely attributable to TM (glycerol and thyroxine decreasing, leucine and glutamine increasing). Lysine was stable in both groups for 3 months, after which it declined in TW while TM showed a modest increase (**Figure 4A**). Mapping revealed that the 10 GAHT-sensitive immunometabolites were associated with a cumulative total of 76 unique immune Gene Ontology Biological Process (GOBP) terms ^13^ (**Figure 4B**; **Extended Data Table 4**), referred to as metabolite-linked pathways.

**Figure 4.**
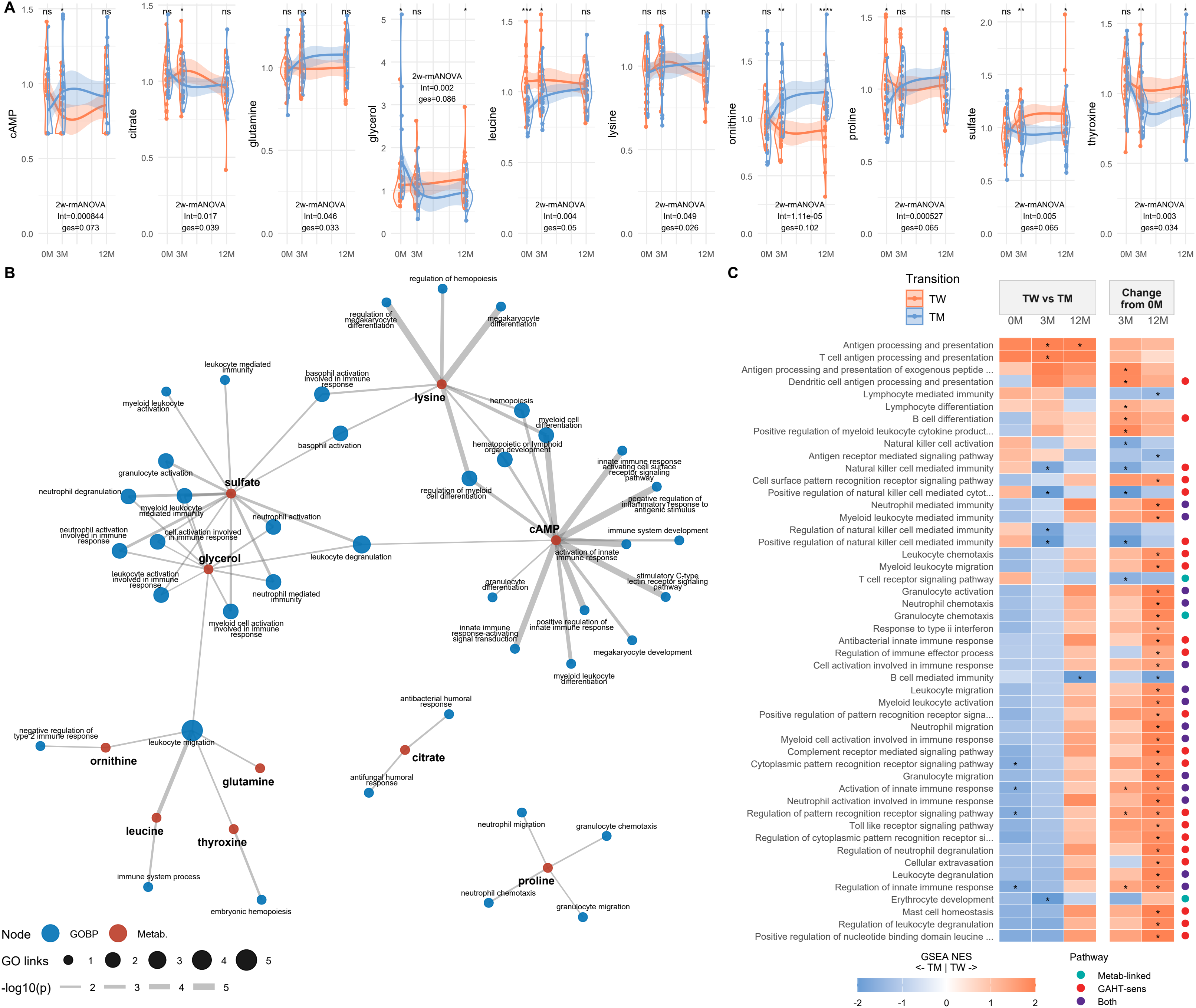
GAHT-sensitive immunometabolites, links to immune functions, and GAHT-related changes in immune pathway activity in the transgender cohort (A) Longitudinal follow-up of immunometabolites in the SEXimmune cohort. Scatterplots depict the temporal trajectories of the 10 GAHT-sensitive immunometabolites (0M, 3M, and 12M, n=20 per group at each visit). Trajectories are stratified by transition group (split violin) with longitudinal changes summarized based on LOESS fits over the 12-month period. Text annotations denote the significance (p) and generalized eta squared (ges) effect size values for the transition × time interaction from 2w-rmANOVA. Asterisks above each time point summarize TW versus TM comparisons within that time point (Mann-Whitney U; ns: p > 0.05; *: p < 0.05, **: p < 0.01, ***: p < 0.001, ****: p < 0.0001). (B) Functional interaction network of immunometabolites and GOBP terms. A force-directed network graph (Fruchterman-Reingold layout) visualizing the relationships between metabolites (red) and GOBP terms (blue). Interactions were extracted from the Maas et al. dataset based on the intersection with metabolites measured in the transgender cohort. Edge thickness corresponds to the significance of the association (−log10 p value), while node size for GOBP terms reflects the number of metabolites linked to each GOBP pathway. For visual clarity, the number of edges depicted for cAMP was limited to the top 15 (of 54); other edges were plotted in full. The GOBP terms linked to the 10 immunometabolites (n = 76) are referred to as metabolite-linked pathways. (C) Gene set enrichment analysis (GSEA) of whole-blood bulk RNA-seq data in 66 samples from 23 individuals (12 TW[n=11, 12, and 12]; 11 TM[n=11, 11, and 9]) for 572 feasible immune GOBP pathways. Left heatmap block: TW versus TM at each visit. Right heatmap block: difference between groups in the change from baseline, at 3 and 12 months. Tile color encodes the normalized enrichment score (NES; orange: higher in TW or larger increase in TW; blue: higher in TM or larger increase in TM; truncated beyond |NES| = 2). Asterisks denote FDR q < 0.10 (BH correction employed within each contrast). Pathways reaching q < 0.10 in at least one contrast are shown, ordered by their median NES across the three visits (TW-biased at the top, TM-biased at the bottom). Dots on the right mark metabolite-linked pathways (teal), GAHT-sensitive pathways (red; transition × time interaction p < 0.05 in GSVA analysis), or both (purple).

To identify longitudinal changes in the immune transcriptome of the transgender cohort, we applied gene set variation analysis (GSVA) and gene set enrichment analysis (GSEA) to bulk RNA-seq data (66 samples; 12 TW and 11 TM). These data originated from our prior study in which the TM direction was analyzed, but were re-extracted from raw sequencing reads based on quality control ^17^. Of the 572 immune GOBP pathways feasible for analysis (≥20 genes, or >50% coverage for sets of 5-19 genes), 123 showed nominal significance for GSVA scores on the transition × time interaction (22 at FDR < 0.10). These were defined as GAHT-sensitive pathways (**Extended Data Table 4**). Of the 46 metabolite-linked pathways testable in the RNA-seq data, 21 were also GAHT-sensitive. The strongest GSVA score signals came from myeloid effector and innate sensing programs, led by mast cell homeostasis (q=0.005), positive regulation of leukocyte degranulation (q=0.022) and regulation of pattern-recognition receptor signaling (q=0.061).

GSEA contrasts at each time point revealed few differences; however, when examined relative to baseline, 35 pathways diverged by 12 months. Thirty-two of these rose more in TW, including myeloid and granulocyte activation, degranulation, migration, and pattern-recognition receptor signaling (**Figure 4C**; **Extended Data Table 4**). Multi-level PLS-DA was performed for GSVA scores (**Figure 5A**). Comp#1 (17.6%) was dominated by the transition × visit interaction (pη^2^=46%), and TW and TM showed a significant difference at 12 months (p=0.002). In contrast to the metabolome in TW, which had shifted early and stabilized by 3 months (**Figure 3A**), the transcriptome showed a significant shift at only 12 months (**Figure 5A**; **Extended Data Table 5**). Comp#2 (6.1%) shifts were positive and similar in TM and TW (pη^2^=57% for visit). Comp#1 discriminators were almost exclusively GAHT-sensitive innate and myeloid pathways (29 of the top 30), whereas Comp#2 was less associated with GAHT-sensitive or metabolite-linked pathways (**Figure 5B and 5C**; **Extended Data Table 5**).

**Figure 5.**
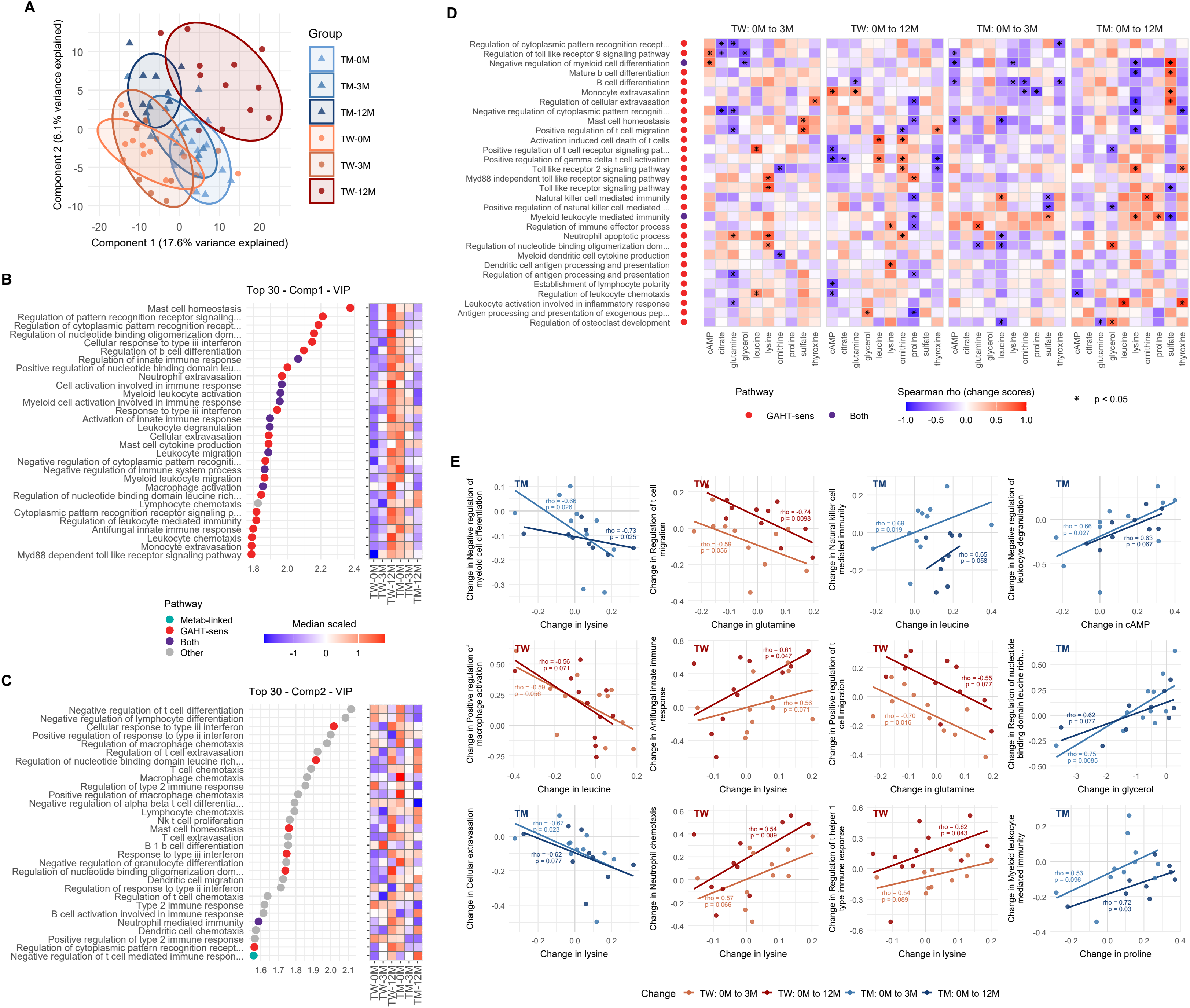
Longitudinal recalibration of immune pathway activity and its coupling with immunometabolite changes in the transgender cohort. (A) Score plot of Components 1 and 2 from multilevel PLS-DA on GSVA scores of 572 immune GOBP pathways in the six transition × visit groups (66 samples, group sizes same as Figure 4C). Components 1 and 2 explain 17.6% and 6.1% of the variance, respectively. Ellipses depict 80% confidence regions under a multivariate t-distribution assumption. TW and TM diverge along Component 1 by 12 months, whereas Component 2 captures a temporal shift shared by both groups. (B and C) Top 30 pathways by VIP score on Components 1 and 2. Dot color marks metabolite-linked (teal), GAHT-sensitive (red), both (purple), or other (grey) pathways. The adjacent heatmap shows the median GSVA score of each pathway in the six groups, scaled across groups. (D) Spearman correlations between individual change scores (later minus earlier visit) in the 10 GAHT-sensitive immunometabolites and GAHT-sensitive pathway scores, calculated within each transition group for the baseline-to-3-month and baseline-to-12-month intervals (n = 9–11 individuals per group and interval). The 30 pathways with the lowest p values across the four blocks are shown, ordered by hierarchical clustering of their correlation profiles. Dots on the left mark pathway involvement as in panel B. Asterisks denote nominal p < 0.05. No metabolite-pathway pair reached q < 0.10 (Extended Data Table 5). (E) The 12 metabolite-pathway pairs with the most consistent association, defined as the same direction of association at 3 and 12 months and ranked by the larger of the two p values. Each point represents one individual’s change from baseline to 3 months (lighter shade) or 12 months (darker shade). The transition group analyzed is indicated with either TW or TM in the top-left corner of each plot. Lines are least-squares fits shown as a visual guide. Labels give Spearman’s rho and p value for each interval. Additional pairs ranked by the stronger p value are shown in Extended Data Figure 5.

### Coupling of immunometabolite and immune pathway changes within transgender individuals

We next asked whether the magnitudes of change in GAHT-sensitive immunometabolites translated similarly to the changes in GAHT-sensitive pathway scores. For each individual, we calculated the change from baseline to 3 and 12 months for the 10 immunometabolites and the 123 GAHT-sensitive pathways. These delta values were correlated to assess metabolite-pathway associations within each transition group (**Extended Data Table 5**). None reached FDR < 0.10. Therefore, we focused on pairs whose association had the same direction at 3 and 12 months, ranking them in order of the poorer p value (**Figure 5D**). Among TM, we found an inverse association between delta values for lysine and negative regulation of myeloid cell differentiation (rho=−0.66 and −0.73; p=0.026 and 0.025 at 3 and 12 months, respectively). In TW, delta values for glutamine and regulation of T cell migration were negatively correlated (rho=−0.59 and −0.74; p=0.056 and 0.010). In TM, changes in leucine were positively associated with changes in NK cell-mediated immunity (rho=0.69 and 0.65; p=0.019 and 0.058) (**Figure 5E**; **Extended Data Figure 5**).

### Immunometabolites and immune pathways in the cisgender population

The Milieu Intérieur (MI) cohort was initiated as a 1000-subject healthy donor cohort for the study of immunologic variance in humans ^18^. To determine how GAHT-sensitive immunometabolites in the MI cohort differed across life stages (males vs females; 20-35, 35-50, 50-70 years), we analyzed abundances in a selected subset (n=853; see Methods for criteria). Five of the GAHT-sensitive immunometabolites had previously been quantified in the MI cohort (via nuclear magnetic resonance–NMR): citrate, glutamine, glycerol, leucine, and lysine. Age was the primary determinant of variance for citrate (p=6.4×10^-21^), glycerol (p=5.7×10^-15^), leucine (p=1.6×10^-12^), and lysine (p=1.4×10^-6^), with no significant sex × age interactions (**Figure 6A**). Citrate, glycerol, and leucine demonstrated consistent sex biases throughout all age groups (citrate and glycerol higher in females, leucine higher in males).

**Figure 6.**
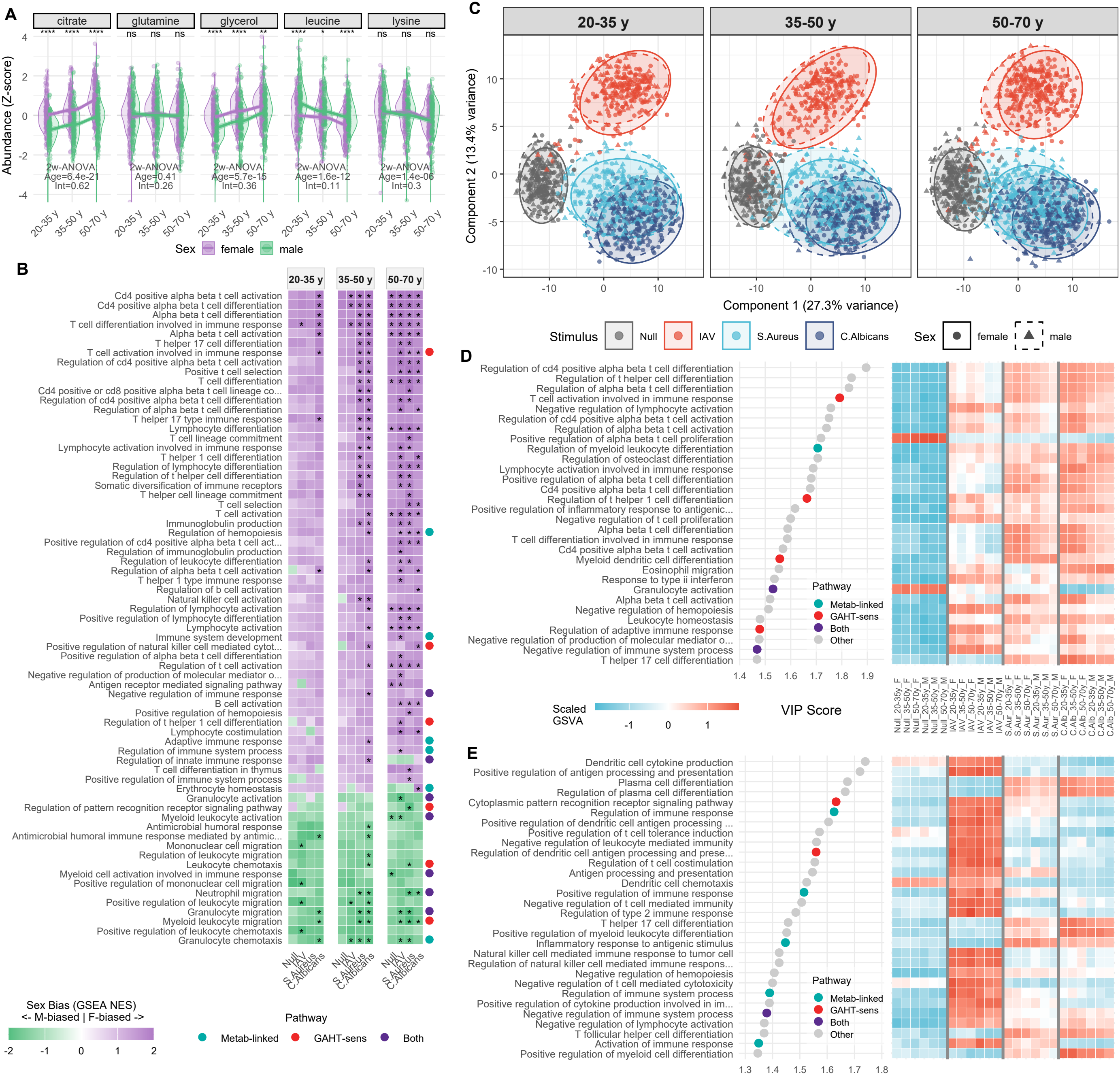
Immunometabolites and sex-biased immune pathway profiles in the Milieu Intérieur cohort. (A) Distributions of the five immunometabolites that could be extracted from the MI cohort (n = 853; 437 females, 416 males) metabolomics data (citrate, glutamine, glycerol, leucine, lysine). Abundances are Z-score transformed for cross-metabolite comparison throughout sex contrasts and life stages (age bins). Asterisks (top) indicate sex contrasts within each age bin (ns: p > 0.05; *: p < 0.05, **: p < 0.01, ***: p < 0.001, ****: p < 0.0001). Text annotations report p values from 2w-ANOVA for the Age and Sex × Age interaction effects. The same data are shown in Extended Data Figure 6A alongside the metabolite-pathway correlations. (B) GSEA-based sex biases stratified for 4 stimuli and 3 age bins using a curated immune-system GOBP background (220 feasible pathways). Tile color encodes the NES of the female-versus-male contrast (purple: female-biased; green: male-biased; truncated beyond |NES| = 2). Asterisks denote BH-adjusted significance (q < 0.05), with corrections performed within each GSEA run. The 69 pathways shown reached significance in at least one of the 12 (4 × 3) GSEA runs; 53 were female-biased and 16 were male-biased. Pathways are ordered by their median NES across the 12 GSEA analyses, with stronger overall female bias at the top and stronger overall male bias at the bottom. Dots on the right mark metabolite-linked (teal), GAHT-sensitive (red), or both (purple) pathways. (C) PLS-DA score plot of Components 1 and 2 derived from the 220 GSVA-derived immune pathway scores across 853 individuals stratified into 24 biological groups based on challenge, age, and sex (4 stimuli × 3 age bins × 2 sexes). Components 1 and 2 explain 27.3% and 13.4% of feature-space variance, respectively. All four immune challenges of each individual were included, with individual points colored by immune challenge, shaped by sex (including line style for ellipses), and faceted by age bin; ellipses depict 95% confidence regions. The type of challenge dominates explained variance on both axes (partial η² = 73.2% on Comp 1, 84.3% on Comp 2), age contributes negligibly (η² = 0.2% on both axes), and sex explains a small but consistent proportion of the variance, larger on Comp 1 (η² = 5.5%) than Comp 2 (η² = 1.3%). Comp 1 separates the unstimulated state from all three pathogen stimuli, while Comp 2 separates viral challenge from the bacterial, fungal and null challenge clusters. (D) Top 30 features by VIP score on Component 1, dominated by adaptive T cell regulatory programs (eg, regulation of CD4+ αβ T cell differentiation, regulation of T helper cell differentiation, regulation of αβ T cell differentiation). Dot color marks metabolite-linked (teal), GAHT-sensitive (red), both (purple), or other (grey) pathways. The adjacent heatmap shows the median GSVA score per biological group, Z-scaled across groups. (E) Top 30 features by VIP score on Component 2, formatted as in panel D. Component 2 features are dominated by antigen-presenting cell and humoral coordination programs (eg, dendritic cell cytokine production, positive regulation of antigen processing and presentation, plasma cell differentiation), consistent with the role of this component in separating viral challenge from null or non-viral challenge.

The MI cohort also included gene expression data for immune-related genes (n=560) obtained from TruCulture whole blood stimulations and measured via Nanostring. The immune stimuli (challenges) we examined included null (non-challenge), viral (influenza A virus), bacterial (*Staphylococcus aureus*), and fungal (*Candida albicans*). The 560 gene expressions were translated into GOBP pathway scores via GSVA using the same feasibility rule as for the RNA-seq data in the transgender cohort, yielding a set of 220 feasible pathways (**Extended Data Table 6**). Eight of the 23 unique pathways linked to the five GAHT-sensitive metabolites (based on **Figure 4B**) were among the 220 pathways. Correlations examined with stratification for sex and age group showed that links were weak under null challenge, but mild-to-moderate relationships emerged under the *S. aureus* and *C. albicans* challenges (**Extended Data Figure 6**).

### Immune biases in cisgender donors and the impacts of age and sex

We also performed GSEA analyses with the same set of feasible pathways to explore transcriptional sex biases of the immune system, revealing 69 immune GOBP terms that showed significant differences in at least one sex-stratified female-versus-male contrast. The great majority were female-biased (53 of 69 pathways), particularly under microbial challenge (**Figure 6B**). Female-biased terms involved various lymphoid functional pathways, including T cell activation and differentiation, B cell activation and immunoglobulin production, and NK cell activation. The largest effect size was detected for CD4+ αβ T cell differentiation (NES=2.46, under viral challenge in 50-70 y). In contrast, there was a much smaller set of male-biased terms, comprising granulocyte and neutrophil activation and migration, myeloid leukocyte trafficking, and pattern-recognition receptor signaling (**Figure 6B**; **Extended Data Table 6**). Notably, half of the male-biased pathways (8 of 16) were among the GAHT-sensitive pathways, compared with 5 of 53 female-biased pathways (Fisher’s exact p=0.001) (**Figure 6B**).

PLS-DA modelling of GSVA-derived immune pathway scores revealed how microbial challenge, sex, and age group were associated with immune response (**Figure 6C**). Comp#1 separated the non-challenged state from all three stimuli, while Comp#2 uniquely separated viral challenge. Type of challenge accounted for the majority of variance (pη^2^=73.2% on Comp#1 and 84.3% on Comp#2), whereas age contributed negligibly (pη^2^=0.24% and 0.25%, respectively) and sex had a small but consistent impact (pη^2^=5.5% on Comp#1 vs 1.3% on Comp#2). Females showed a positive shift along Comp#1 over males within each stimulus regardless of age (Cohen’s d 0.41–0.57). Comp#1 was dominated by adaptive T cell-regulatory programs (**Figure 6D**). Comp#2 reflected an antigen-presenting and humoral signature (**Figure 6E**, **Extended Data Table 6**). Seven of the top 30 pathways in Comp#1 were metabolite-linked and/or GAHT-sensitive (8/30 for Comp#2).

### Hormone-independent links between immunometabolites and immune function

We examined the correlations between metabolites and circulating hormones (**Figure 7A**) and detected notable relationships (**Figure 7B**). Because the hormonal impacts could confound metabolite-immune associations, we performed sex- and stimulus-stratified multivariable regression of GSVA pathway scores on each of the five immunometabolites, adjusting for age, neutrophil and lymphocyte counts, and all 17 hormones. Molecule-pathway pairs reaching FDR significance (q ≤ 0.15) with a minimum absolute β of 0.025 in at least one contrast were visualized (**Figure 7C**). Nine of the 51 pathways retained in these models were GAHT-sensitive or metabolite-linked, including the NK and Th1-related pathways (**Figure 7C**). The metabolite-pathway associations detected by the models showed modest but consistent biases for sex and relationship direction (**Extended Data Table 7**).

**Figure 7.**
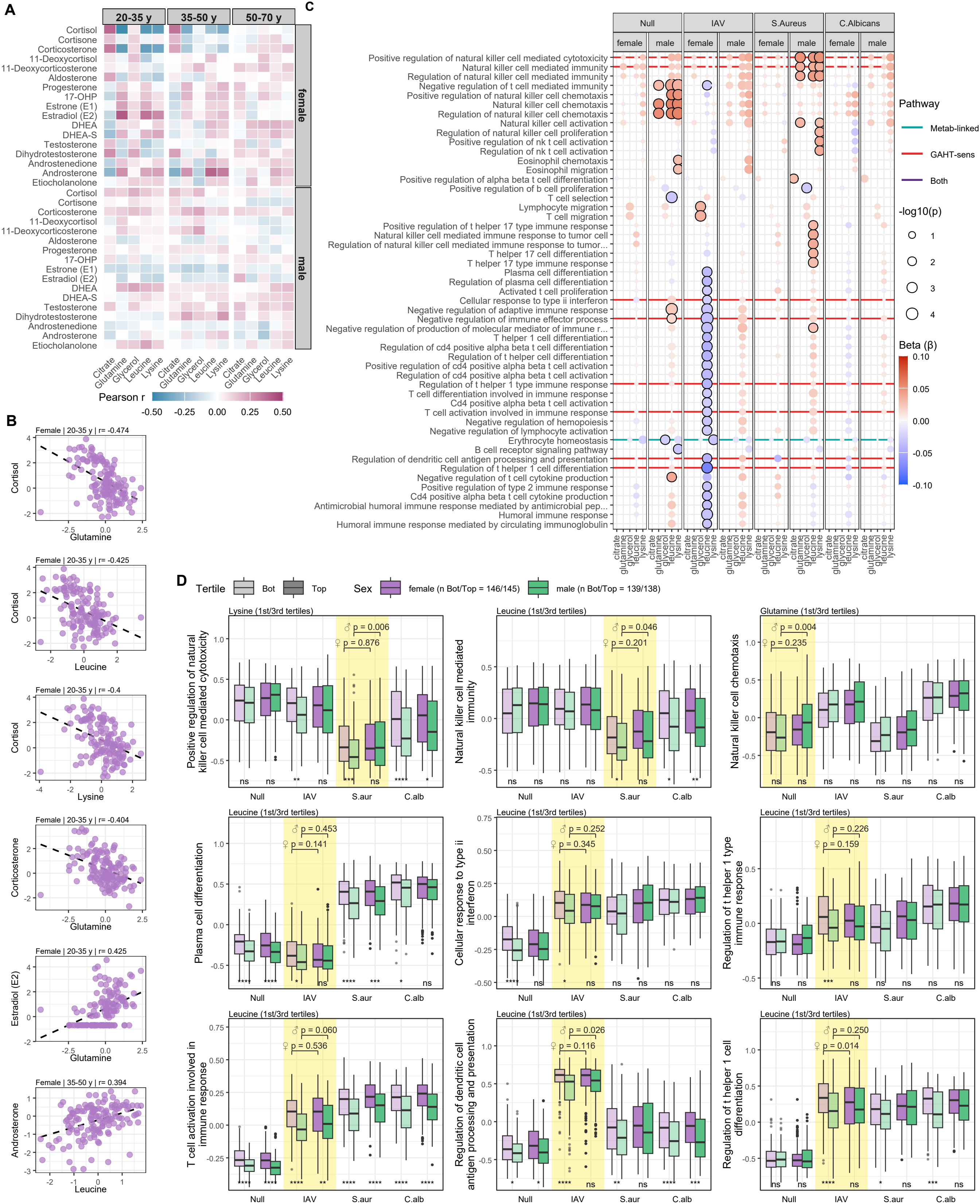
Metabolite-hormone-immune pathway relationships, independent links, and examination of immune pathways based on metabolite tertiles in the Milieu Intérieur cohort (A) Pearson correlation heatmap between the five MI-quantified immunometabolites (citrate, glutamine, glycerol, leucine, lysine) and the 17 circulating steroid hormones, faceted by sex (rows) and age bin (columns). Hormones are ordered by class (cortisol-related, progesterone/estrogen-related, DHEA, androgens). Tile color maps the correlation coefficients, truncated beyond Pearson |r| = 0.5. (B) Scatterplots of the six strongest metabolite-hormone correlations from panel A, on Z-scored axes with a dashed linear fit, each annotated with sex, age group. and Pearson r. (C) Hormone-adjusted multivariable linear regression of GSVA pathway scores on each of the five z-scored immunometabolites, stratified by sex × challenge (8 contrasts) and adjusted for age, neutrophil count, lymphocyte count, and the 17 steroid hormones. A metabolite-pathway pair was retained if it reached q ≤ 0.15 and |β| ≥ 0.025 in at least one contrast, in which case all eight contrasts of the pair are plotted. Dots are colored by standardized β, sized by raw p value (−log10), and outlined in black for q < 0.15 (BH correction within each sex × stimulus stratum). Horizontal lines mark metabolite-linked (teal), GAHT-sensitive (red), or both (purple) pathways. Pathways (y-axis) are clustered hierarchically by their β profile across all contrasts. Across all 220 pathways, the proportion of positive leucine coefficients was 48%, 58%, 65% and 75% in males and 49%, 20%, 55% and 30% in females under null, IAV, S. aureus and C. albicans stimulation, respectively. (D) Tertile-stratified comparisons of representative metabolite–pathway associations from panel C, selected to illustrate NK-related and GAHT-sensitive pathways (all pairs achieving selection criteria are shown in Extended Data Figure 7). Each subpanel plots GSVA scores for one pathway across the bottom (Bot, lowest third) and top (Top, highest third) sex-specific tertiles of the relevant metabolite under all four stimuli (S.aur: S. aureus; C.alb: C. albicans), with the challenge in which the association was identified highlighted in yellow. Boxplots are colored by sex (purple: female; green: male) and shaded by tertile (light: Bot; dark: Top). Tertiles were computed within each sex and the middle tertile is omitted. Resultant group sizes for the Bot and Top tertile groups are given in the legend. Brackets show within-sex (Top vs Bot) p values for the highlighted challenge, and asterisks below the boxes summarize between-sex (female vs male) comparisons within each tertile (ns: p > 0.05; *: p < 0.05, **: p < 0.01, ***: p < 0.001, ****: p < 0.0001). All comparisons used Welch’s t-tests and are reported with nominal p values. The regression β and q values are given in Extended Data Table 7.

### Natural killer cells show a male-exclusive functional switch which relates to immunometabolite abundance

Exclusive to males and under null challenge, higher glutamine, leucine, and lysine levels were independently associated with greater GSVA scores for NK cell chemotaxis (**Figure 7C**). Consistently, males in the highest glutamine tertile had higher NK cell chemotaxis scores than those in the lowest tertile (p=0.004), whereas female responses were unassociated with metabolite tertile (p=0.235) (**Figure 7D; Extended Data Figure 7**). All three compounds associated with NK cell chemotaxis under null stimulation were found to show associations with NK cell activity under bacterial challenge. Consistently, under bacterial challenge, males in the top metabolite tertile had higher scores versus the bottom tertile for positive regulation of NK cell-mediated cytotoxicity (lysine; p=0.006) and NK cell-mediated immunity (leucine; p=0.046), whereas females did not (p=0.876 and p=0.201). This paralleled the score coupling between NK cell-mediated immunity and leucine observed among TM **(see Figure 5E).** Within-tertile sex contrasts revealed that both NK responses were female-biased in the low-metabolite tertile (p=6.4×10^-4^ and p=0.019), whereas this female advantage disappeared in the high-metabolite tertile (p=0.521 and p=0.160) (**Figure 7D; Extended Data Table 7**).

### Leucine abundance sex-selectively associates with adaptive response under viral challenge

In females, the independent links between metabolites and pathways were most notable for leucine under viral challenge, with exclusively negative coefficients. The strongest hits were related to adaptive immunity, including T helper 1 cell differentiation, regulation of CD4+ αβ T cell activation, humoral immune response, and plasma cell differentiation (**Figure 7C**). In tertile comparisons under viral challenge, high-leucine females had lower scores for regulation of Th1 cell differentiation than low-leucine females (p=0.014), with a similar trend for plasma cell differentiation (p=0.141). By contrast, high-leucine males had higher scores for regulation of dendritic cell antigen processing and presentation (p=0.026) (**Figure 7D**). Between sexes, females scored higher than males in the low-leucine tertile for all six viral-challenge pathways (p=7.8×10^-10^ to 0.046). In the high-leucine tertile, five of these pathways no longer showed sex bias (**Figure 7D; Extended Data Table 7**).

## DISCUSSION

This study characterizes how GAHT-based sex hormone realignment recalibrates metabolism in transgender individuals and reveals immunometabolite alterations that may contribute to the sex hormone-dependent regulation of human immunity. TW experienced few but high-magnitude metabolite set enrichments, most dominantly in steroid and sulfation metabolisms, whereas TM demonstrated a higher number of enriched sets with lower enrichment scores that failed to survive correction –consistent with prior studies exploring the metabolic implications of GAHT ^19^.

We identified 321 metabolites with a significant bias between TW and TM in at least one time point, 130 of which demonstrated sex-bias reversal during GAHT. Around 60% of these were classified within amino acid, lipid or peptide metabolism. Many of these features were higher in TW at baseline but favored TM after GAHT. This might suggest that masculinization induces metabolic changes resembling male puberty, which includes higher basal metabolic rate, lean body mass, and circulating amino acids ^20–25^. Despite the potential for BMI-related impacts on metabolite abundance ^24^, metabolic markers yielding significant differences between the sexes are known to retain significance when adjusted for BMI ^26^.

The metabolic trajectories of TM and TW converged toward their affirmed sex without fully aligning. TM experienced gradual changes, whereas TW appeared to reach a stable metabolic profile by 3 months, likely due to anti-androgen therapy ^27,28^. The gradual shift in TM consisted of increases in many amino acids, androgenic steroids, and peptides; whereas TW changes were dominated by steroids. Trajectory clustering showed that about half of the features retained baseline sex biases (clusters 1 & 2). By contrast, substantial proportions of amino acids, carbohydrates, metabolomics-based lipids, and peptides followed the bias-reversal archetypes (clusters 4 & 5), and most lipidomics features increased in both groups (clusters 3 & 6). The TAG class showed a minor decline in TW but increased in TM, in agreement with the sex bias among cisgender individuals ^29^. Available evidence shows that progestogens and estrogens generally reduce circulatory TAG levels ^30^, while the impacts of testosterone are complex. In hypogonadal males, testosterone replacement decreases TAGs ^31,32^; whereas, hyperandrogenism caused by polycystic ovary syndrome is associated with increased TAG levels ^33^, supporting prior results for masculinizing GAHT ^34,35^ and may have relevance for cardiovascular and metabolic risks ^35–37^.

The identification of 10 GAHT-sensitive immunometabolites with distinct longitudinal trajectories that can be linked to 76 immune pathways is the central immunometabolic finding of this work. Several of these deserve a closer look. Ornithine is associated with negative regulation of type 2 immune responses and leukocyte migration ^13^. Testosterone increases arginine-to-ornithine conversion while limiting the conversion of ornithine to glutamate, effectively favoring an ornithine excess ^38,39^. Its rise in TM and decline in TW supports the known sex biases in type 2 immunity ^6^ and leukocyte trafficking ^40^. Sulfate is linked to neutrophil and granulocyte activation / granulation, which might be explained by sulfated glycan ligands that mediate leukocyte trafficking ^41,42^. Sulfation is also a mechanism of steroid hormone regulation / metabolization ^43,44^. Despite similar baselines, sulfate increased in TW and marginally declined in TM, which may be explained by the rising sulfation demand in TM due to the rise in androgens; whereas, demand may have decreased in TW since androgens were depleted through treatment ^45,46^. We observed a TM-specific decline in glycerol, which can modulate neutrophil and myeloid function ^47^. Testosterone depletes glycerol by suppressing lipolysis in adipose tissue, thus supporting increased myelopoiesis and leukocyte-endothelium interactions ^48^, which has been observed in recipients of masculinizing therapy ^49^. Leucine is a canonical mTORC1 activator ^50,51^ and a key substrate for lymphocyte proliferation and effector functions ^52,53^. It increased in TM while TW showed a marginal decline. Glutamine is linked to NK function via cMyc-dependent programming ^54^ and has also been shown to promote CD8+ T cell function ^55^. Although glutamine levels were largely stable in TW, it increased among TM. Lysine is associated with myeloid cell and basophil functions ^13^, and recent studies have linked lysine metabolism to cytotoxic T cell function ^56^. Prior evidence regarding lysine levels in GAHT recipients is conflicting, with corroborating findings in some ^57^ but not all studies ^39^.

Transcriptomic profiling showed that GAHT also reshaped immune functions. GAHT-sensitive pathways were dominated by myeloid effector and innate sensing programs, which rose significantly in TW while changes in the TM group rarely reached significance. This asymmetry provides additional context to the androgen-dependent suppression of innate immunity. We previously showed that testosterone suppressed type I interferon responses and enhanced TNF and NK cell IFN-γ responses in TM ^17^; however, these occurred under immune stimulation. Taken together, it appears that the impacts of testosterone on innate responses emerge under challenge, whereas estrogen causes delayed but overt changes at rest. Corroborating evidence pointing to the inflammatory state-dependent impacts of androgens exists ^58,59^. These hormone-related asymmetries were evident throughout our analyses, exemplified by the temporal differences in metabolic and transcriptional recalibration. In TM, both the metabolome and transcriptome shifted gradually over 12 months. In TW, the metabolic shift was complete by 3 months while changes in the immune transcriptome occurred afterwards. Unlike circulating metabolites, myeloid transcriptional programs are largely established during myelopoiesis, and therefore, could remain stable before introduction of new cells from hormone-recalibrated hematopoietic progenitors ^60^. The early metabolic shift could also contribute to myeloid reprogramming ^61,62^. For instance, sulfate rose by 3 months in TW and is linked to activation / degranulation of neutrophils and granulocytes for which transcriptional changes were observed at 12 months.

Assessment of GAHT-sensitive pathways in the MI cohort showed that they were over-represented among the male-biased pathways (8 of 16 versus 5 of 53 female-biased pathways). As mentioned previously, TW experienced rises in many of these male-biased immune responses, including pattern recognition receptor signaling, myeloid leukocyte activation, and migration / chemotaxis of immune cells. Therefore, the advantages brought by estrogen elevation on these pathways as a whole might outweigh the attenuation caused by the decline in androgen signaling ^63,64^.

The strongest male-specific finding independently linking immunometabolite abundance to immunity was a functional switch in NK cell functioning. Glutamine, leucine, and lysine correlated with NK chemotaxis in the unchallenged immune system of males but with NK cytotoxicity / response under bacterial challenge. NK cells are sensitive to substrates with activation pathways linked to cMyc and mTORC1 ^54,65,66^. The male-exclusivity of the relationships we observed points to a previously uncharacterized sex bias, which may link to poor infectious outcomes and the severity of bacterial sepsis in males ^67,68^ as well as defining an immune pathway that may necessitate monitoring among transgender individuals. Changes in leucine and NK cell-mediated immunity were positively coupled at both 3 and 12 months among recipients of masculinizing GAHT, indicating that the change in the abundance of leucine was positively correlated with the change in NK cell immunity even before transcriptomic changes occurred. The emergence of the NK cell-leucine link through testosterone treatment alone among individuals with XX chromosomes points to a metabolite-mediated hormonal regulation of NK function independent of sex chromosomes.

In cisgender females and under viral challenge, leucine was an independent negative correlate of multiple adaptive pathways. Leucine is a substrate utilized by adaptive immune cells through SLC7A5-mediated uptake (glutamine via SLC1A5), which is vital for T-cell clonal expansion, effector differentiation, and activation of mTORC1 ^52,69^. Indeed, pDCs and effector T cells strongly express SLC7A5 and cellular activation further increases expression of this transporter ^70,71^, consistent with the higher DC antigen-processing scores we observed among high-leucine males. Furthermore, overall assessment of links among males shows that leucine coefficients shift from an even positive/negative split at rest toward positive values under different challenges. Although most of these positive links did not survive FDR correction, the broad shifts suggest that leucine-related changes in immune function are both stimulus-dependent and sex-biased. Accordingly, the female advantage in viral-response pathways was confined to the low-leucine tertile and was lost or attenuated with high leucine abundance. Taken together, circulating amino acids might act as sex-specific modulators of immune transcription, setting a supply threshold for immune functions particularly among males, whereas the ability of female cells to maintain response despite substrate constraints could partially explain the female advantage in adaptive immunity ^40^.

We must describe several limitations. The transgender cohort was small, particularly regarding transcriptomics data (12 TW and 11 TM). The two cohorts differed in transcriptomic platform (RNA-seq vs NanoString), metabolomics platform (LC-MS/MS vs NMR), and immunometabolite coverage (5 of 10 measured in MI). The inverse associations between leucine and adaptive pathways in females are not explained by substrate limitation and necessitate further study.

In summary, GAHT recalibrated the metabolome and immune transcription in both transgender groups, with gradual changes for TM, while TW showed early stabilization of the metabolome but delayed and largely positive changes in immune pathways. We identify 10 GAHT-sensitive immunometabolites cumulatively linked to 76 immune pathways. We also identify 123 GAHT-sensitive immune pathways dominated by innate and myeloid programs. In the cisgender population, we found that leucine, lysine, glutamine, and glycerol demonstrated sex- and stimulus-specific independent relationships with multiple immune transcriptional programs. In particular, the male-exclusive NK cell switch between chemotactic vigilance (at rest) and cytotoxicity (bacterial challenge) may be a unique metabolite-associated regulatory mechanism. The corroborating leucine-NK function link among TM suggests that androgen exposure triggers this relationship irrespective of sex chromosomes. Male adaptive responses may also be disproportionately constrained by substrate availability while females achieve commensurate or superior responses in low-metabolite conditions. The immunometabolome may act as a link between sex hormone exposure and immune phenotype, with implications for sex-biased disease susceptibility and the metabolic and immune consequences of long-term GAHT.

## Data Availability

All data produced are available online at (https://doi.org/10.5281/zenodo.24721537). This does not include data from the Milieu Interieur cohort, which are third-party data held by the Milieu Interieur consortium (Institut Pasteur) and were used with approval from the consortium. They can be requested through the MI Data Access Request Form (https://www.milieuinterieur.fr/en/)

## Acknowledgements

This project received funding from the European Research Council (ERC) under the European Union’s Horizon 2020 research and innovation programme (grant agreement No. 949607, SEXimmune). Additional funding was provided by the Knut and Alice Wallenberg Foundation (grant No. 2022.0146), the Göran Gustafsson Foundation, the Tore Nilsons Foundation, the Magnus Bergvall Foundation, the Selander Foundation, the Swedish Society of Medicine, the Åke Wiberg Foundation, and the Cornell Foundation. Milieu Intérieur is managed by the Agence Nationale de la Recherche and is supported by the French government’s Invest in the Future program; reference ANR-10-LABX-69-01 (awarded to Darragh Duffy and Lluis Quintana-Murci).

## METHODS

### Study Design and Ethics

Forty adult individuals undergoing GAHT were enrolled between 2017 and 2023 at Swedish specialist centers for transgender medicine in Stockholm, Uppsala, Linköping, and Umeå. The cohort comprised 20 trans women (TW) and 20 trans men (TM), all of whom had been diagnosed with gender dysphoria according to ICD-10 criteria (F64.0: Transseuxualism). Subjects were eligible for inclusion given that they were older than 18 years of age, were not in menopause (for TM), had no prior history of GAHT or hormone use (except for those used for contraceptive purposes), and had sex hormone levels within reference ranges at baseline. Individuals with autoimmune diseases, immunodeficiencies, recent surgical history, and signs of ongoing infection or inflammation were excluded from the study.

All participants provided written informed consent prior to enrollment. Subjects were followed up for a year, with data and samples collected at baseline (before initiation of GAHT), 3 months, and 12 months. The study plan was approved by the Swedish Ethical Review Authority (Approval code: 2016/1422-31/1). All steps and processes adhered to the Helsinki Declaration and its amendments.

### Follow-up and Sex Hormone Measurements

Body Mass Index (BMI), white blood cell count (WBC), Hemoglobin, and C-reactive protein (CRP) levels were recorded at each follow-up. Blood samples were collected via forearm venipuncture into appropriate tubes at baseline, 3 months and 12 months. Following centrifugation (1500 g, 4 °C) to obtain plasma, aliquots were used for hormone quantification via a validated liquid chromatography with tandem mass spectrometry (LC-MS) assay ^72^. Measured hormones included Total testosterone, Dihydrotestosterone (DHT), Androstenedione, Estradiol, Sex hormone binding globulin (SHBG), Prolactin, Dehydroepiandrosterone (DHEA), Estrone, Progesterone, and 17α-Hydroxyprogesterone (17α-OHP). Bioavailable testosterone was calculated from testosterone values based on a formula that employed SHBG and albumin values in the calculation, as described previously ^17^. Additional plasma aliquots were immediately stored at -80 °C until they were transferred for metabolomics and lipidomics.

### Gender-Affirming Hormone Therapy

All hormone regimens and dosing schedules were prescribed according to clinical practice guidelines for transgender health care. Masculinizing therapy was testosterone alone, while feminizing therapy consisted of estrogen combined with either gonadotropin-releasing hormone (GnRH) analog treatment (triptorelin) or androgen blockade (cyproterone acetate). In TM, testosterone monotherapy was in the form of intramuscular testosterone undecanoate. The first two injections were administered at baseline and at 6 or 12 weeks, and the injections were continued every 10–12 weeks thereafter, in accordance with patient requirements and the standard of care guidelines (version 8) ^73^. The dosage range was 625 to 1000 mg. Initiation dosage was reduced in individuals with low BMI, dosage checks / adjustments were routinely carried out after the 4th injection, and cases with elevated hematocrit also received appropriately lowered dosages. TW received either triptorelin (11.25 mg administered every 12 weeks) or cyproterone acetate (12.5 mg every three days in one participant), combined with estrogen administered via transdermal preparations. Transdermal estrogen regimens were used at doses ranging from 1 to 4 mg per day for gel formulations or 100 to 200 μg applied twice weekly for patches. In addition, one participant received intramuscular injections of estradiol valerate (5 mg/ml, 1 ml administered weekly) as estrogen therapy, and another participant received adjunctive medroxyprogesterone acetate (10 mg daily) together with triptorelin and estradiol gel.

### Metabolomics and Lipidomics Data Acquisition and Handling

Data were obtained with the ‘Global Discovery Panel’ (metabolomics) and ‘Complex Lipids Panel’ (lipidomics) analyses performed by Metabolon (Morrisville, NC, USA). All samples (n = 120) had been run in a single batch. A total of 1179 metabolites (923 named, including partially-characterized, and 256 unknown) were identified in the Global Discovery Panel and quantified with peak-area data. In this metabolomics data set, 19628 (13.9%) datapoints from the total of 141480 were missing. These missing quantification results are considered to reflect levels lower than the limit of detection, and therefore, value imputation was utilized after performing median-scaling of measured data. Imputation was performed for each metabolite by replacing missing data with the minimum median-scaled value for said metabolite. Metabolic pathway data reported by Metabolon (‘Super Pathway’ and ‘Sub Pathway’) were imported into the data set. The super pathway categories and the number of quantified compounds falling into each category were: Amino Acid (n = 223), Carbohydrate (n = 28), Cofactors and Vitamins (n = 36), Energy (n = 10), Lipid (n = 306), Nucleotide (n = 42), Partially Characterized Molecules (Par Char Mols; n = 29), Peptide (n = 46), and Xenobiotics (n = 203). There were 104 unique sub pathways.

The Complex Lipids Panel yielded 14 lipid classes and 950 lipid species. Lipid classes and the number of lipid species falling under each category were: Cholesteryl ester (CE; n = 26), Monoacylglycerol (MAG; n = 25), Diacylglycerol (DAG; n = 59), Triacylglycerol (TAG; n = 518), Phosphatidylcholine (PC; n = 91), Phosphatidylethanolamine (PE; n = 108), Phosphatidylinositol (PI; n = 27), Lysophosphatidylcholine (LPC; n = 18), Lysophosphatidylethanolamine (LPE; n = 17), Sphingomyelin (SM; n = 12), Ceramide (CER; n = 12), Hexosylceramide (HCER; n = 12), Lactosylceramide (LCER; n = 12), and Dihydroceramide (DCER; n = 13). The lipidomics data were comprised of both absolute and relative concentrations for classes (total of relevant species values) and species. Absolute concentrations (in µM) were extracted. Imputation was performed as described previously, again following median scaling of data.

### Metabolomics Analyses

Metaboanalyst was used to analyze the impact of feminizing and masculinizing GAHT on metabolite sets, pathways, and disease signatures (www.metaboanalyst.ca). Comparisons were based on baseline versus 12-month data in both TM and TW. Before analyses, we manually checked and confirmed (or corrected) the HMDB (Human Metabolome Database) IDs of all quantified metabolites reported by Metabolon. Checks were performed by matching metabolites via the compound ID conversion function of Metaboanalyst. Initially, matching results were improved by addressing spelling errors or using synonyms and then re-matching. Metabolites that were not being recognized or had no HMDB IDs were manually identified by searching for the metabolite via its common name, PubChem ID, KEGG ID, or INCHIKEY identifier. Compounds that had been reported with multiple HMDB IDs were defined with a single ID that best represented the metabolite. The resultant HMDB ID set was verified by cross-matching for at least two of these identifiers; however, in rare cases wherein only one match could be found, cross-matching was based on confirmation with CAS or ChemSpider identifiers. After this process, data containing the corrected HMDB IDs were uploaded to perform the enrichment analyses (metabolite sets, disease signatures) and the topology-based pathway analysis.

Metabolite sets and disease signatures were analyzed by performing Quantitative Metabolite Set Enrichment (QSEA) based on peak area data (raw metabolomics output) for each compound. The SMPDB (The Small Molecule Pathway Database) library was used. Blood-based signatures were utilized to assess disease signatures. For TW, a total of 767 compounds were examined with 3186 (10.5%) missing data points –which were replaced with one-fifth of the lowest-detected values for each compound. There was a total of 765 metabolites examined in the TM group, with 2931 (9.7%) missing data points that were replaced in the same manner. Normalization was performed by median scaling, and values were transformed to log10 and mean-centered. These settings were selected based on visual inspection of histogram distributions to create a Gaussian distribution-like output. Pathway analysis was again based on SMPDB pathway libraries and was performed with the ‘Global test’, employing relative-betweenness centrality.

### Coverage of Sex Biases Throughout Follow-up

The metabolomic data were also analyzed in detail to identify baseline sex biases and bias reversal throughout follow-up. For this purpose, metabolites were compared between the TM and TW groups at all three time points by employing Student’s t-tests. Parameters that demonstrated significance (raw p) in at least one comparison were selected and those with consistent bias (higher in TM or TW) throughout all time points were defined as having sex biases that were ‘Unaffected’ by GAHT. Features that showed a reversal in bias were categorized based on whether the change occurred early (3 months) or late (12 months), or was transient (early flip, but return to baseline bias at 12 months). To summarize the changes in sex bias throughout time, we calculated the ratio between the group-wise mean values at each time point, with TW values as the numerator and TM values as the denominator (TW / TM) –reported as log2 values.

### Multivariate Dimensionality Reduction

Dimensionality reduction was performed via multilevel PLS-DA using the ‘mixomics’ package in RStudio. The multilevel approach was deemed necessary to understand within-subject variations while accounting for between-subject variability (inter-individual differences in metabolism). We utilized results to identify features best suited to classify transition-related alterations. De-identified subject IDs were assigned to each patient and were used to define the multilevel parameter. The primary PLS-DA analysis included follow-up measurements (sex hormones, hemoglobin etc), the entire metabolomics dataset, and lipid classes (excluding individual species), yielding a total feature count of 1207. A second multivariate analysis was performed to include lipid species alongside the rest of the data and included follow-up measurements, all metabolites, and all features from the lipidomics data, reaching a final feature count of 2157 (**Extended Data Figure 1**). A third analysis was performed to assess whether steroids dominated the 2D space distribution (first two components) by excluding all quantified hormones and all steroid-related compounds in the metabolomics data set (**Extended Data Figure 2**).

Median-scaled data were transformed to natural logarithm values before performing PLS-DA. To exclude extreme outliers, values greater than the 99.5th percentile of the whole data set were winsorized, resulting in replacement of 713 (0.5%) data points for the primary analysis. Additionally, variables with near-zero variance (n = 36 for primary PLS-DA, n = 93 for secondary PLS-DA; **Extended Data Table 3**) were excluded from the PLS-DA input, and therefore, a final total of 1171 metabolites were entered into the primary multilevel PLS-DA analysis. The six groups emerging from the longitudinal study design (TM and TW – each with baseline, 3 months, 12 months data) were entered as the categories. The first two components emerging from PLS-DA were plotted by using the ‘ggplot2’ package after extracting necessary data from the mixomics output. Ellipses for each group were created to represent an 80% confidence interval based on a multivariate t-distribution assumption. Next, the variable importance scores (VIP scores) for the components were extracted with regard to the six groups (top 100 variables for Comp#1 and top 60 for Comp#2, determined with relevance to a VIP value of 2). These variables were then categorized based on primary pathways (Super Pathway – as reported by Metabolon) and then ordered within-pathways according to decreasing VIP values. Heatmaps were generated to summarize the abundance of these discriminatory features in each of the six groups.

We performed variance partitioning using Type III ANOVA on a transition × visit interaction model fit separately for Comp #1 and #2 (car package, orthogonal contr.sum contrasts), with partial eta-squared (pη^2^) and 95% confidence intervals as the effect-size metric (effectsize package). Per-subject displacement vectors were computed by subtracting baseline scores from 3-month and 12-month scores on each component (Δ₁, Δ₂), and additionally between the two follow-up timepoints (3 vs 12 months). Two-dimensional Euclidean displacement magnitudes (√(Δ₁² + Δ₂²)) were calculated for each interval to assess the direction and amount of change for both TM and TW. Per-component and total-magnitude displacements were compared between TM and TW using two-sided Mann-Whitney U tests. Also, joint 2D displacement vectors at each follow-up were tested via Hotelling’s T². Finally, PERMANOVA was performed on the score space (Comp#1 and Comp#2) using Euclidean distance to test the impacts of transition, visit, and their interaction. Transition data showed R2 values of 0 as anticipated based on the multilevel design.

### Identifying Trajectory-based Feature Clusters and Pathway Membership

The changes in the levels of metabolomic and lipidomic features were analyzed with respect to their trajectories during GAHT. Mfuzz fuzzy c-means clustering was used to classify the trajectories, thereby identifying archetypical modes of change in the entire feature landscape. The clustering input included 2064 features comprising the follow-up measurements, metabolites, individual lipid species, and lipid class totals. For each feature, the median value within each transition × visit combination (TM, TW; baseline, 3 months, 12 months) was computed and standardized to mean zero and unit standard deviation via Mfuzz::standardize in order to focus the analysis on trajectory shape rather than magnitudes. Features with non-finite values or zero variance across the six trajectory points were excluded at this step (n = 108, leaving a final total of 1956 features for clustering). The ‘fuzzifier m’ was estimated empirically via Mfuzz::mestimate (m = 1.75). The number of clusters (K) was selected based on biological interpretability and determined via the Dmin curve, which showed a plateau in minimum centroid distance at 5 to 6 K (∼1.00) and a minor but relevant drop after K = 6, indicating redundancy beyond 6 clusters.

The characterization of cluster members was based on Super Pathways (including the follow-up measurements and unknown categories; n = 12), for which enrichment per cluster was computed using one-sided Fisher’s exact tests on 2×2 contingency tables based on defined memberships (in-cluster × in-super pathway). The background data for each cluster was defined as all member features. Benjamini-Hochberg (BH)-based FDR corrections were applied within each cluster. Percentage-wise distribution of category members to each cluster was visualized alongside the enrichment results.

### Immunometabolome Relationships

To investigate immunometabolome relationships, we leveraged a reference library established by Maas et al. ^13^ which reported metabolites annotated with HMDB IDs and their functional associations with immune processes based on Gene Ontology Biological Process (GOBP) terms. In our data, we employed two-way repeated-measures ANOVA on untransformed values to identify whether there were GAHT-related significant differences in the trend of each metabolite (interaction p value; within-groups factor: time, between-groups factor: transition). Finally, to extract the subset of metabolites that were differentially impacted by GAHT type as well as being associated with immune functions, our set of significant metabolites was matched with the library via HMDB IDs, yielding the final set of GAHT-sensitive immunometabolites. The GOBP terms that were linked to any GAHT-sensitive metabolite were defined as metabolite-linked pathways.

### Bulk RNA Sequencing in the GAHT Cohort

Whole-blood samples for RNA sequencing were collected at the same visits. Sample collection, RNA extraction, library preparation, and sequencing information were described previously ^17^. We re-processed reads with the nf-core/rnaseq pipeline v3.26.0 (GRCh38 Ensembl 116) using salmon for transcript quantification, and gene-level length-scaled counts were analyzed. RNA-seq libraries were matched to metabolomics samples by individual and visit (n = 86). Libraries that failed sequencing quality control (n = 13), or appeared to have been prepared with a different library protocol in one sequencing run (n = 6), were excluded from the present study. Sample identity was verified with sex-chromosome genes (XIST; RPS4Y1, DDX3Y and KDM5D). One library with an estimated 5% of foreign RNA was also excluded (threshold ≥ 1%). The final data set therefore comprised 66 libraries from 23 individuals (12 TW, 11 TM; Extended Data Table 4).

Globin genes were removed and lowly expressed genes were filtered with edgeR::filterByExpr (18,419 genes retained). Counts were then TMM-normalized and converted to log2 counts per million. Libraries had been sequenced in four runs, so run effects were estimated with limma in a model that protected the transition × visit design and accounted for repeated sampling of individuals (duplicateCorrelation, individual as blocking factor). These run effects were subtracted from the log2 counts per million. The correction was verified by principal component analysis (which showed expected XX versus XY separations) and by comparing sample correlations within and between individuals and runs. The corrected data were used for all analyses.

### Immune pathway scores and GAHT-sensitive pathways

Immune GOBP gene sets (GO:0002376 “immune system process” and all descendant terms; MSigDB C5 via the msigdbr package) were restricted to expressed genes. The pathway feasibility rule was applied as follows: ≥20 expressed genes for a set or >50% of the set’s genes expressed (for sets of 5– 19 genes). This was restricted with an upper limit of 500 genes to exclude broad parent terms. A final number of 572 feasible pathways were left. GSVA scores were calculated for each sample (GSVA package v2.0.7, Gaussian kernel) within a background of immune genes annotated to these terms (n = 2103) in order to provide analogous analysis to the immune-focused NanoString panel used in the MI cohort (detailed in the relevant methods section).

Since several individuals were missing single time points, 2w-rmANOVA would have dropped subjects listwise. We therefore opted to analyze pathway trajectories via limma, using a means model of the six transition × visit groups and the individual as a random effect (duplicateCorrelation), which retained all individuals in the analysis (n = 23). Changes from baseline within each group were tested with moderated t-statistics (BH correction within each contrast), and the time and transition × time effects with moderated 2-df F-tests. Pathways with a nominally significant transition × time interaction (p < 0.05) were defined as GAHT-sensitive pathways, similar to the exploratory selection of GAHT-sensitive metabolites (FDR reported in supplementary). Finally, we also assessed concordance by performing 2w-rmANOVA on subjects with complete visit data (n = 20), which revealed very high agreement. GAHT-sensitive and metabolite-linked pathways were marked in all subsequent analyses and figures.

### Gene set enrichment

GSEA was based on gene-level moderated t-statistics from the same limma design, applied to the batch-corrected expression data. Contrasts were designed to directly compare TW vs TM at each visit (positive NES: higher in TW). We also examined the contrasts between the changes from baseline to 3 and 12 months between the groups (in these analyses, positive NES meant a larger increase in TW). Genes were ranked within the immune gene universe and enrichment was computed with fgseaMultilevel (gene-set size 5–500). Pathways with FDR < 0.10 were reported. Whether immune genes as a whole shifted relative to the rest of the transcriptome was tested separately for each contrast. Immune genes as a whole showed only negligible shifts relative to the rest of the transcriptome (median moderated t differences ≤ 0.26 across contrasts; Extended Data Table 4), indicating that these pathway-level differences did not reflect a global change in immune gene expression.

### Multivariate analysis

Multilevel PLS-DA was performed on the GSVA scores (572 pathways; six transition × visit groups). Scores were analyzed as described for the metabolomics data: variance partitioning, per-individual displacement, Hotelling’s T^2^ and PERMANOVA. The 30 pathways with the highest VIP scores on each of the first two components were summarized with heatmaps of scaled group medians, as described previously.

### Coupling of immunometabolite and pathway changes

For each individual, changes in the 10 GAHT-sensitive immunometabolites (untransformed values) and the 123 GAHT-sensitive pathway scores were calculated from baseline to 3 months, from baseline to 12 months, and from 3 to 12 months. Change scores were correlated within each transition group using Spearman’s correlation (GSVA-to-metabolite), with BH correction performed within each group × interval (1230 tests). To assess whether the number of nominally significant pairs exceeded chance, metabolite change scores were shuffled between individuals within each group (1000 permutations), and the observed number of pairs with p < 0.05 was compared with the permutation distribution. For visualization, the 30 pathways with the lowest p values across the 3- and 12-month intervals were shown (Figure 5D). Pairs with the same direction of association at 3 and 12 months were ranked by the larger of the two p values (Figure 5E) or by the smaller (Extended Data Figure 5).

### Milieu Intérieur Data and Analyses

To validate and extend the immunometabolomic findings from our transgender cohort, we analyzed subjects with available relevant data from the Milieu Intérieur (MI) cohort (n = 909 subjects) ^18^. While analyses were ongoing, we received an update regarding continued and withdrawn consents by MI participants, and a list of re-consenting participants was provided to us (27 October 2026). Fortunately, all donors included in our analyses had reconsented and were therefore included in the study. From this subset, we selected a strictly filtered sub-cohort of healthy individuals and participants were stratified by biological sex and into three age bins representing different stages of life (20–35, 35–50, and 50–70 years). The filtering for our sub-cohort was performed to ensure results were independent of diseases and/or medication use that could impact metabolism. Participants were excluded from the analyses if they had reported use of any medication that did not fall in the following categories: non-steroidal anti-inflammatory drugs (NSAIDs), oral contraceptives, or hormone replacement treatments. Additionally, clinical diagnoses of hypercholesterolemia, thyroid disease, or hypertension (excluding ocular) were used for exclusion. These exclusions resulted in a final cohort of 853 subjects (437 females, 416 males). Critically, women using oral contraceptives or hormone replacement therapy were included in the data set to maximize the power of downstream analyses and ensure a representative female population. Potential biases or confounding effects introduced by these treatments were addressed by incorporating mass-spectrometry-derived concentrations of 17 steroid hormones as continuous covariates in relevant analyses, allowing adjustment for hormonal profiles regardless of whether the levels were endogenous or exogenous.

### Hormone quantification

Circulating steroid hormone levels in the MI cohort were quantified from EDTA-treated plasma using the AbsoluteIDQ Stero17 kit (Biocrates, Austria) via high-performance liquid chromatography-tandem mass spectrometry (LC-MS/MS), as described before ^74^. This platform provided quantification of 17 steroids across five major pathways: glucocorticoids (Cortisol, Cortisone, 11-deoxycortisol), mineralocorticoids (Aldosterone, Corticosterone, Deoxycorticosterone), progestogens (Progesterone, 17-OHP), androgens (Testosterone, Dihydrotestosterone–DHT, Androstenedione, Androsterone, Etiocholanolone, DHEA, DHEA-S), and estrogens (Estrone–E1, Estradiol–E2). Data were obtained from the MI consortium data repository and Z-scores were calculated for each hormone.

### NMR metabolomics

Systemic metabolic profiles in the MI cohort were measured from heparinized plasma and acquired via Nuclear Magnetic Resonance (NMR) spectroscopy using the Carr-Purcell-Meiboom-Gill (CPMG) sequence for small molecule detection and the Nuclear Overhauser Effect Spectroscopy (NOESY) sequence for lipid-rich profiles ^75^. For the present study, small molecule data were extracted only from the CPMG spectrum. Metabolite-specific buckets were identified using a string-matching algorithm against the CPMG spectral database, followed by manual refinement to exclude overlapping signals from structurally similar compounds (eg, excluding isoleucine from leucine buckets and isocitrate from citrate buckets). For metabolites represented by multiple spectral buckets, abundance was calculated as the sum of all characteristic bucket intensities. Prior to downstream modeling, these values were Z-score standardized. The extraction showed that five of our 10 GAHT type-sensitive immunometabolites had been quantified via NMR in the MI cohort (citrate, glutamine, glycerol, leucine, and lysine).

### Gene expression profiling

Immune-related gene expression had been quantified from whole-blood stimulation conditions (TruCulture) using the NanoString nCounter platform ^76^. The present study included data from the following stimuli: Null, Influenza A virus, *Staphylococcus Aureus*, and *Candida Albicans*, selected to examine the non-challenged gene expression status as well as changes induced by representative viral, bacterial, and fungal exposures. The output data set was obtained from the MI consortium and a final panel of 560 genes involved in immune pathways were included in the analyses. This quantification provided the primary transcriptomic data for all subsequent Gene Set Enrichment and Gene Set Variation analyses (GSEA and GSVA, respectively), with gene expression data classified into GOBP terms.

### Differential enrichment and sex biases

We performed GSEA to identify biological processes demonstrating sex bias. A rank-based approach was utilized where genes were ordered by the t-statistic derived from a limma linear model comparing females and males (female - male) within each age-stimulus group (20-35, 35-50, 50-70 years for each stimuli). As such, a Normalised Enrichment Score (NES) of > 0 indicated female-biased pathway activity, while NES < 0 indicated male-biased pathway activity. Pathway significance was determined using 10000 permutations via the fgsea package. To ensure biological relevance, we retained only feasible pathways, meaning those that were represented by at least 20 genes or had >50% coverage of the pathway despite being represented by fewer genes (5-19), the same approach described for the transgender group.

### Subject-level pathway scores

Gene Set Variation Analysis (GSVA) was employed to calculate individual enrichment scores for all patients under each immune challenge. This was performed by using the GSVA package (v2.0.7) with a Gaussian cumulative distribution function and scores were calculated for the feasible pathways. The subject- and stimulus-level GSVA scores were used for subsequent metabolic-immune coupling analyses as well as regression analyses to assess independent impacts of metabolites on pathways.

### Multivariate dimensionality reduction

To identify the primary drivers of biological variance among groups formed on the bases of stimulation, age, and sex (24 unique biological groups: 4 stimuli × 3 age groups × 2 sexes) in the MI cohort, we performed PLS-DA using the mixomics package with GSVA scores entered into the model. Ultimately, VIP scores were extracted for Comp#1 and#2 to identify the top 30 discriminatory features. The variance contributions of stimulus, age, and sex to each PLS-DA component were quantified using Type II ANOVA on a main-effects linear model (car package), with pη^2^ as the effect-size metric (effectsize package). The female-male offset on Comp#1 was further quantified within each stimulus using Cohen’s d on score values.

### Independent relationships between metabolites and pathway scores

To examine the relationship between systemic metabolites and immune pathway activity, we integrated the MI cohort GSVA scores with the five GAHT-sensitive immunometabolites that had been quantified via NMR (citrate, glutamine, glycerol, leucine, lysine). For an initial unadjusted view, Pearson correlation coefficients were calculated between metabolite abundances and GSVA scores within each sex × age × stimulus stratum. To assess whether the metabolite-pathway coupling was independent of systemic endocrine variation, we then performed multivariable linear regression separately for every combination of metabolite, GSVA pathway, sex, and stimulus. Each model regressed a single GSVA pathway score on one metabolite as the predictor of interest, adjusted for age (continuous), neutrophil count, lymphocyte count, and the panel of 17 circulating steroid hormones (Z-scored) as covariates. BH correction was applied within each sex × stimulus stratum. Molecule-pathway pairs that reached adjusted significance (q < 0.15) with a minimum effect size of |β| ≥ 0.025 in at least one of the eight sex × stimulus strata were retained for visualization. Pathways were ordered by hierarchical clustering on the Euclidean distance of regression coefficients.

Based on the independent metabolite-pathway relationships, GSVA scores of individuals with high (top tertile) and low (bottom tertile) metabolite concentrations were compared to illustrate these associations without model assumptions. Tertiles were calculated separately for each sex. Top and bottom tertiles were compared within each sex, and females and males were compared within each tertile, using Welch’s t-tests (Cohen’s d as effect size). All pairs selected by the regression analysis for glutamine, leucine and lysine are shown in Extended Data Figure 7. Figure 7D shows selected pairs chosen to illustrate NK-related and GAHT-sensitive pathways, with highlights used for the stimulus in which the association was identified. These comparisons are descriptive follow-ups of the BH-adjusted regression and are reported with nominal p values; the corresponding regression β and q are given in Extended Data Table 7.

### Statistics and Bioinformatics

All processing and statistical analyses were performed by employing R v4.4.2 on RStudio 2026.01.0+392 “Apple Blossom” Release (49fbea7a09a468fc4d1993ca376fd5b971cb58e3, 2026-01-04) for Windows, with relevant packages like tidyverse, effectsize, rrvgo, rstatix, ggplot2, limma v3.62.2, edgeR v4.4.2, gsva, fgsea v1.32.4, mixOmics v6.30.0 and others described above ^77^. Supportive analyses were performed with SPSS (v25; IBM, Armonk, NY, USA). Continuous data were summarized with mean ± standard deviation (SD), while categorical data were summarized with absolute and relative frequencies (n and %). Categorical data were analyzed with appropriate chi-square tests or the Fisher’s exact test (or its Freeman-Halton extension). For continuous data, we performed the one-way ANOVA or the Friedman test to assess temporal changes within groups, while between-groups analyses were based on the Student’s t, Welch’s t or the Mann-Whitney U tests with respect to assumptions. Correlations were assessed with Pearson’s or Spearman’s coefficients depending on parametricity and effect sizes were given by Pearson’s r or Spearman’s rho (ρ). Two-way repeated-measures ANOVA was employed to analyze longitudinal trend differences in the two GAHT groups, with transition status (TM, TW) as the between-subject factor and time (baseline, 3 months, 12 months) as the within-subject factor alongside effect sizes given as generalized eta squared (ges) where relevant (η²G; rstatix). Two-way ANOVA was used for analysis of the MI cohort data stratified for sex and age bins. Differences in temporal trends between analyzed groups for both repeated and independent measures were interpreted based on the significance of the interaction term. Between-group differences in metabolite levels were expressed as log2-transformed ratios of group means (TW/TM) and limma contrasts were given as differences in GSVA scores. In the MI regression models, metabolite levels were z-scored across the cohort, so that β coefficients represent the change in GSVA score per 1-SD increase in metabolite level. Where the Welch’s t-test was applied, mean differences were reported with 95% CIs and the appropriate Cohen’s d calculation for group SDs (√[(SD₁² + SD₂²)/2]).

The significance threshold for raw p values was defined as an alpha error of 5% (p < 0.05). The false discovery rate was controlled with the Benjamini-Hochberg (BH) correction, with q thresholds of 0.05–0.15 as specified for each analysis. Large language models (LLMs) were used for the generation/clean-up of code used for analysis and/or visualization on RStudio, without directly supplying raw or processed data to the model. Writing was sparingly edited with LLMs on a statement-by-statement basis. The commercial models used included Google’s Gemini Pro (3.0+) and Anthropic’s Claude Opus (4.6+). We also deployed local LLMs on LMStudio when assessing aggregated data or entire code blocks for confirmatory purposes (Google’s Gemma 4 12B and 26B). No analyses were directly performed by any local or commercial models.

## Data Availability

Processed (batch-normalized, imputed) metabolomics and lipidomics data, feature annotations, MetaboAnalyst result files, and bulk RNA-seq gene-level counts with sample metadata for the GAHT cohort are openly available on Zenodo (https://doi.org/10.5281/zenodo.24721537). Individual-level clinical and hormone data for the GAHT cohort contain sensitive personal information and cannot be shared openly under the GDPR and national regulations. These data are available from the corresponding author on reasonable request for academic, non-commercial research; requests will be answered within 4 weeks. Data from the Milieu Interieur cohort are third-party data held by the Milieu Interieur consortium (Institut Pasteur) and were used with approval from the consortium, received in summer 2025. They can be requested through the MI Data Access Request Form (https://www.milieuinterieur.fr/en/; contact).

## Code Availability

All R code used for the analyses and figures is available on Zenodo (https://doi.org/10.5281/zenodo.24721537)

---

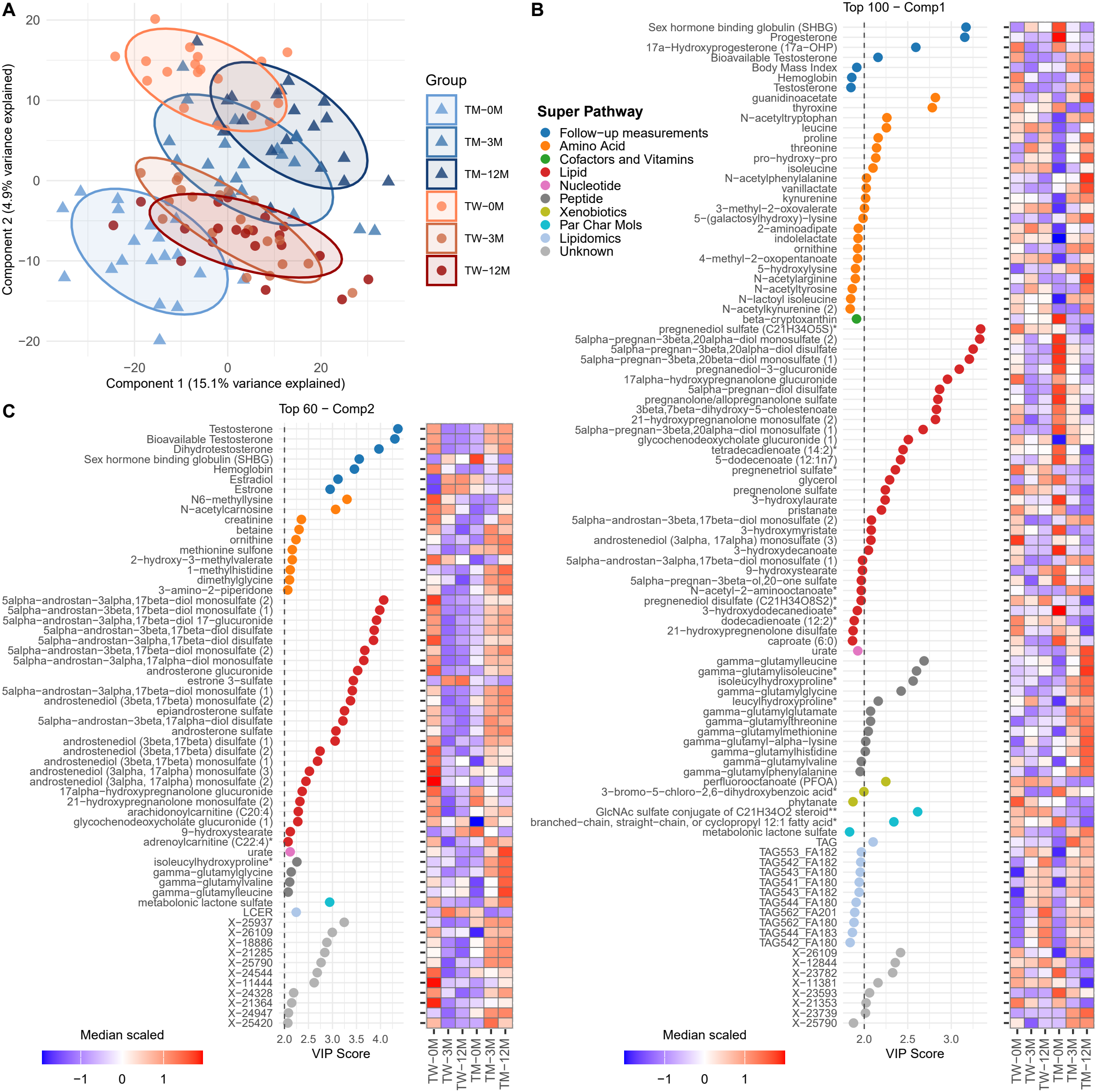

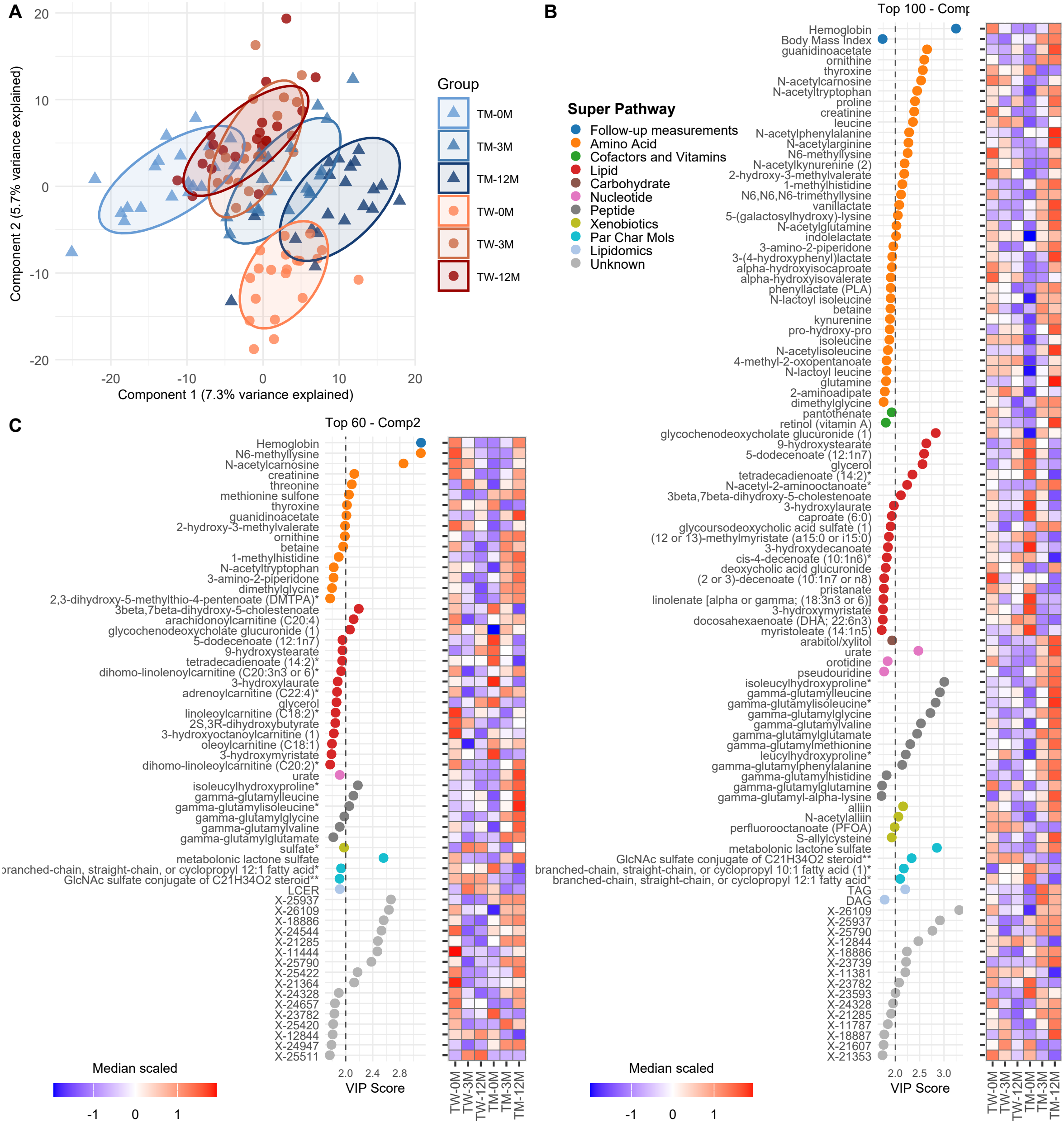

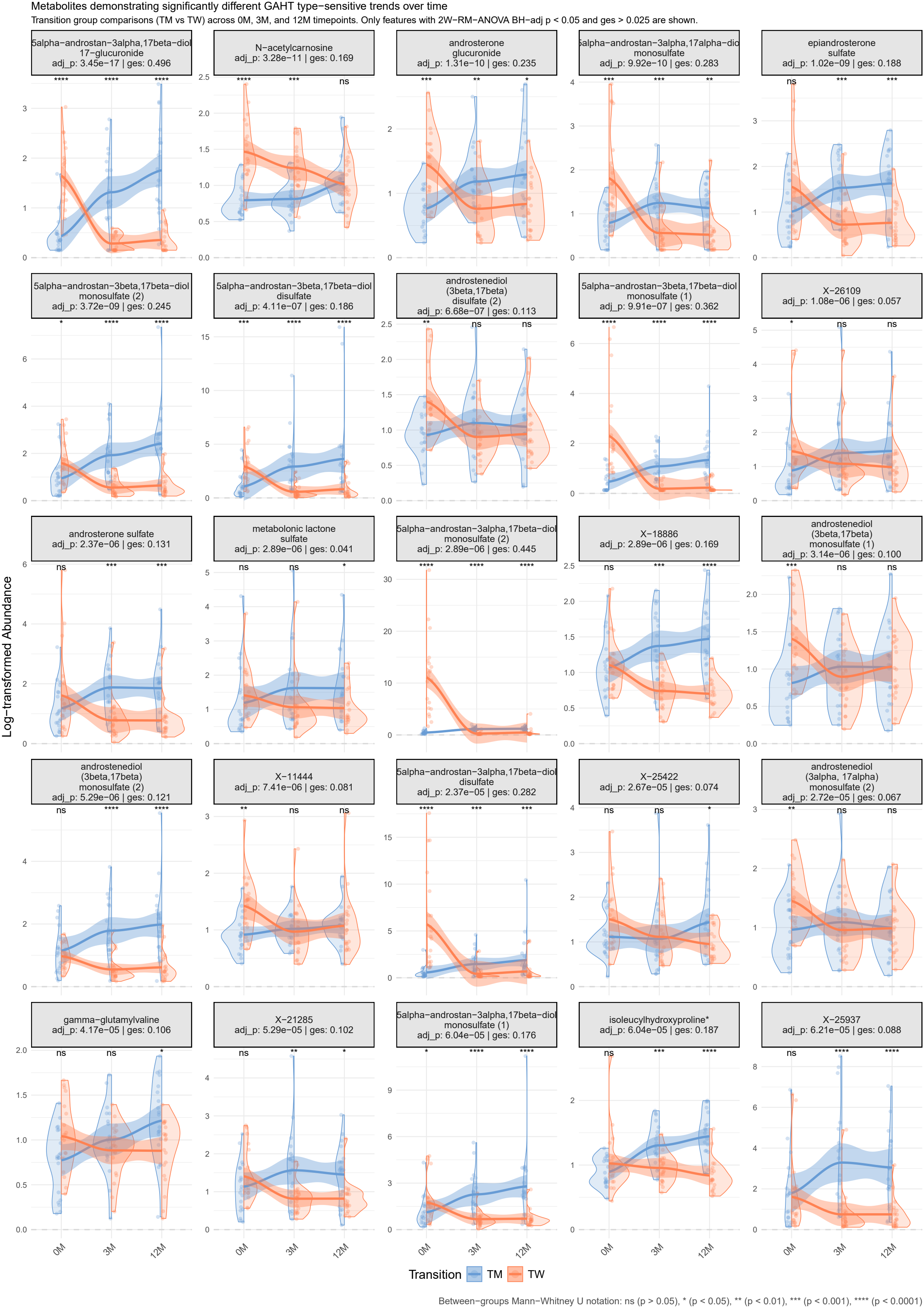

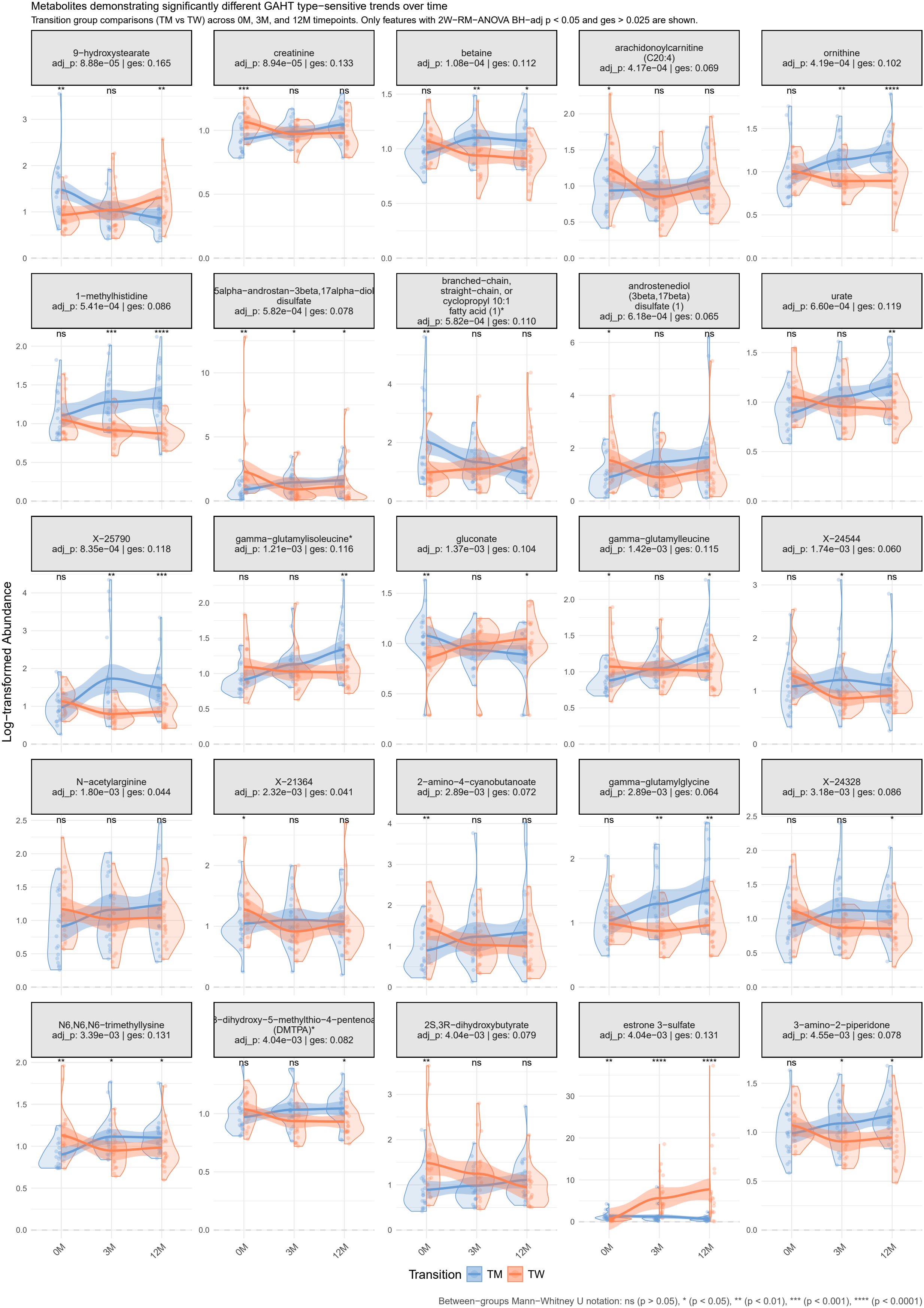

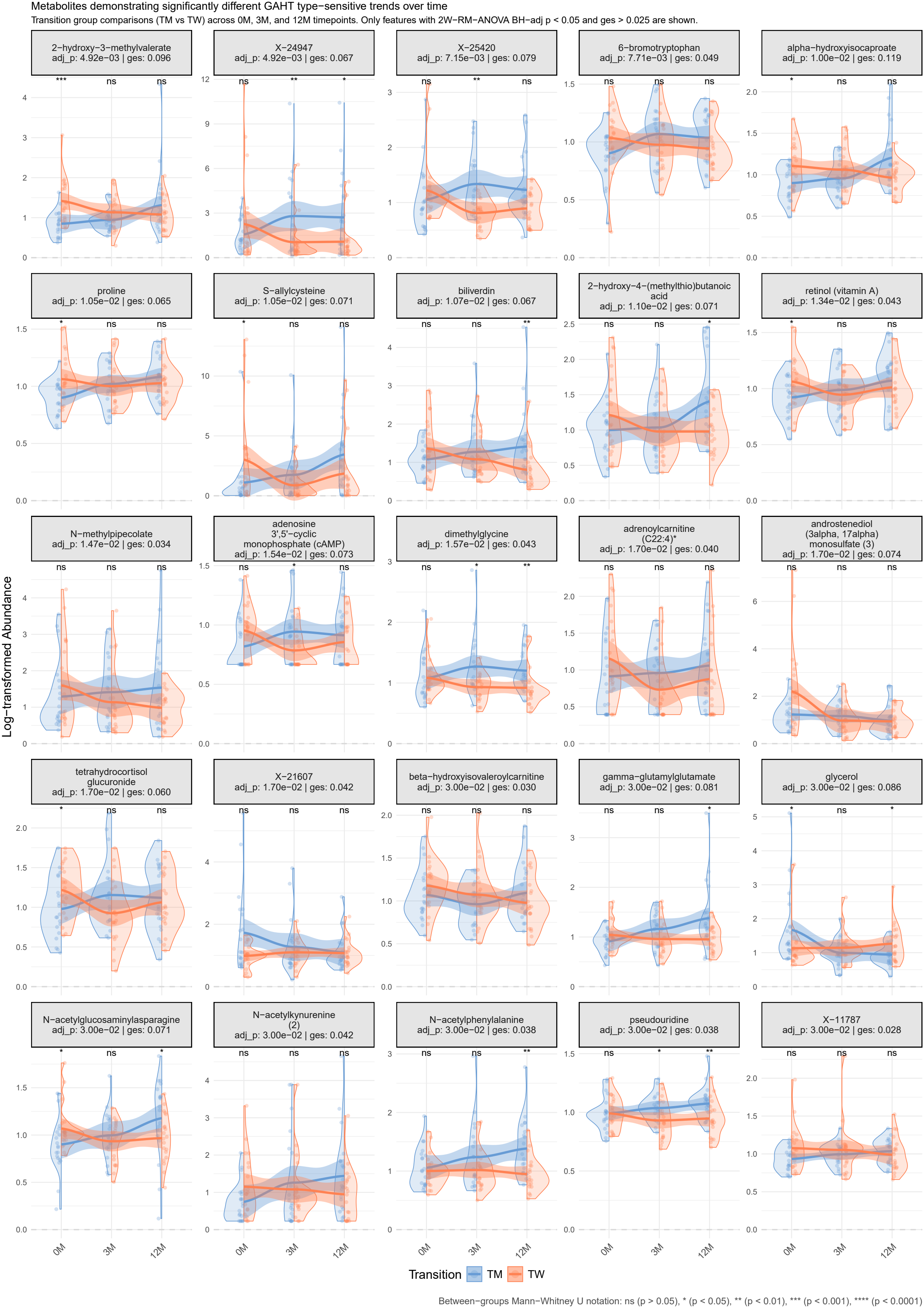

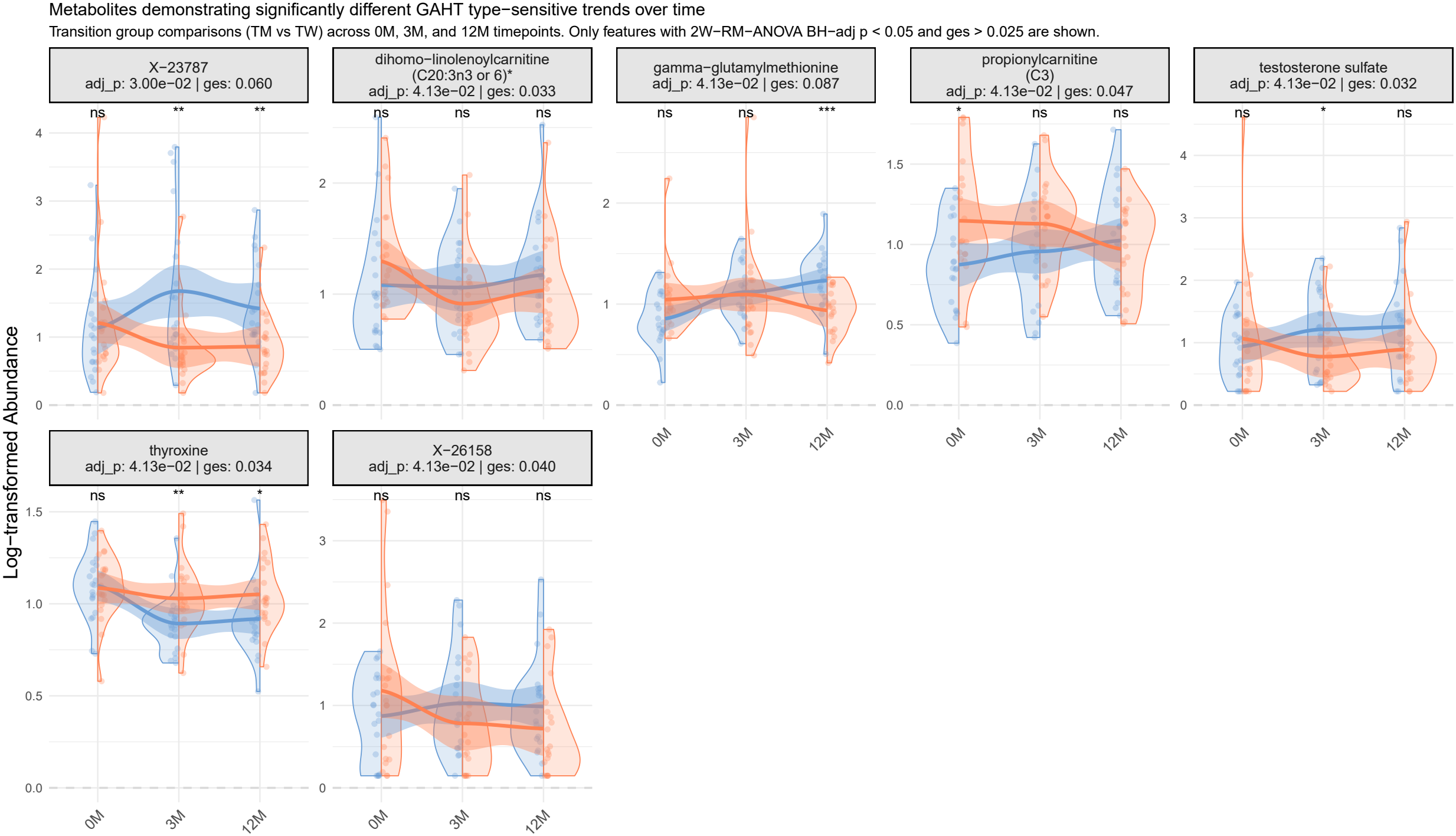

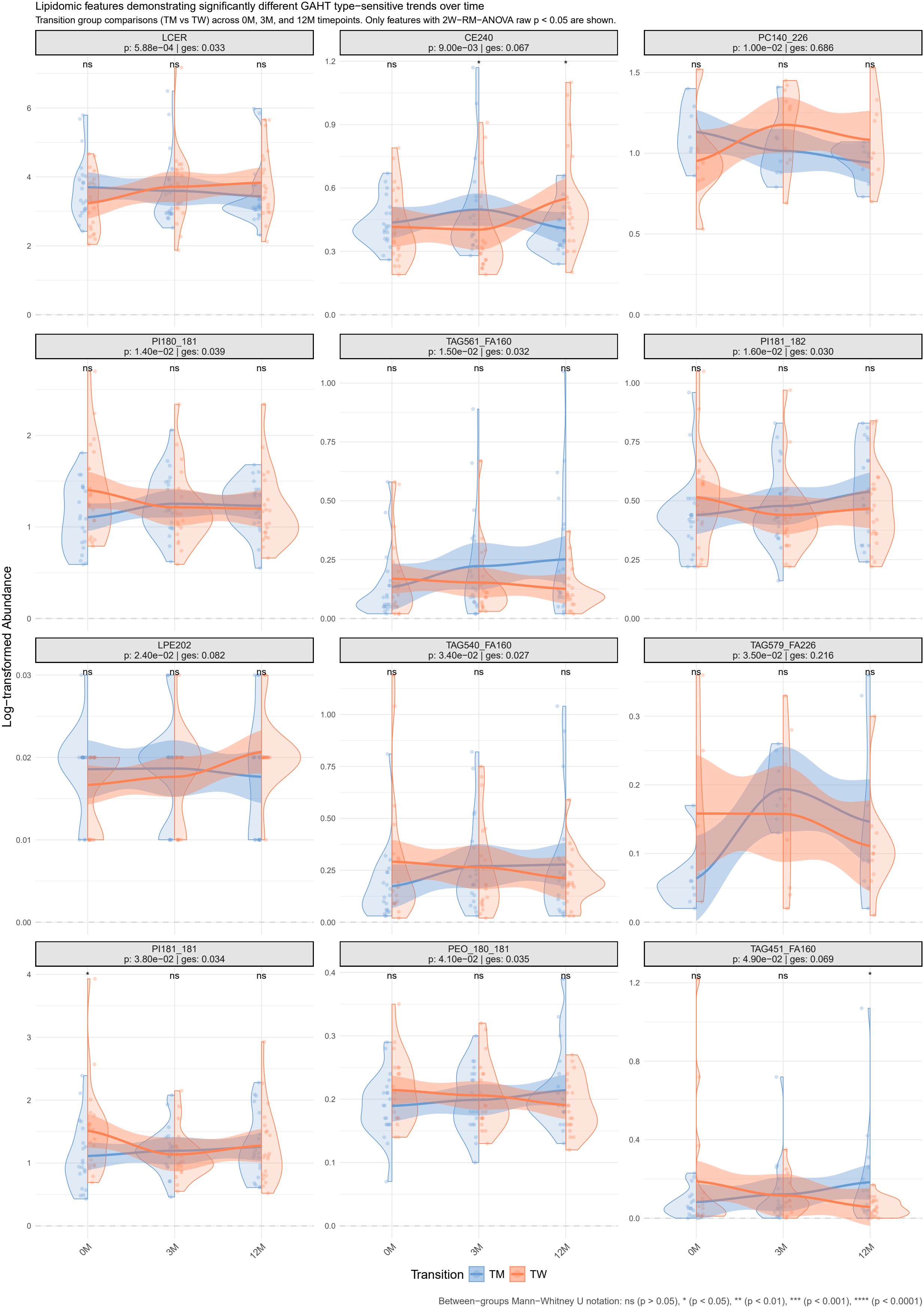

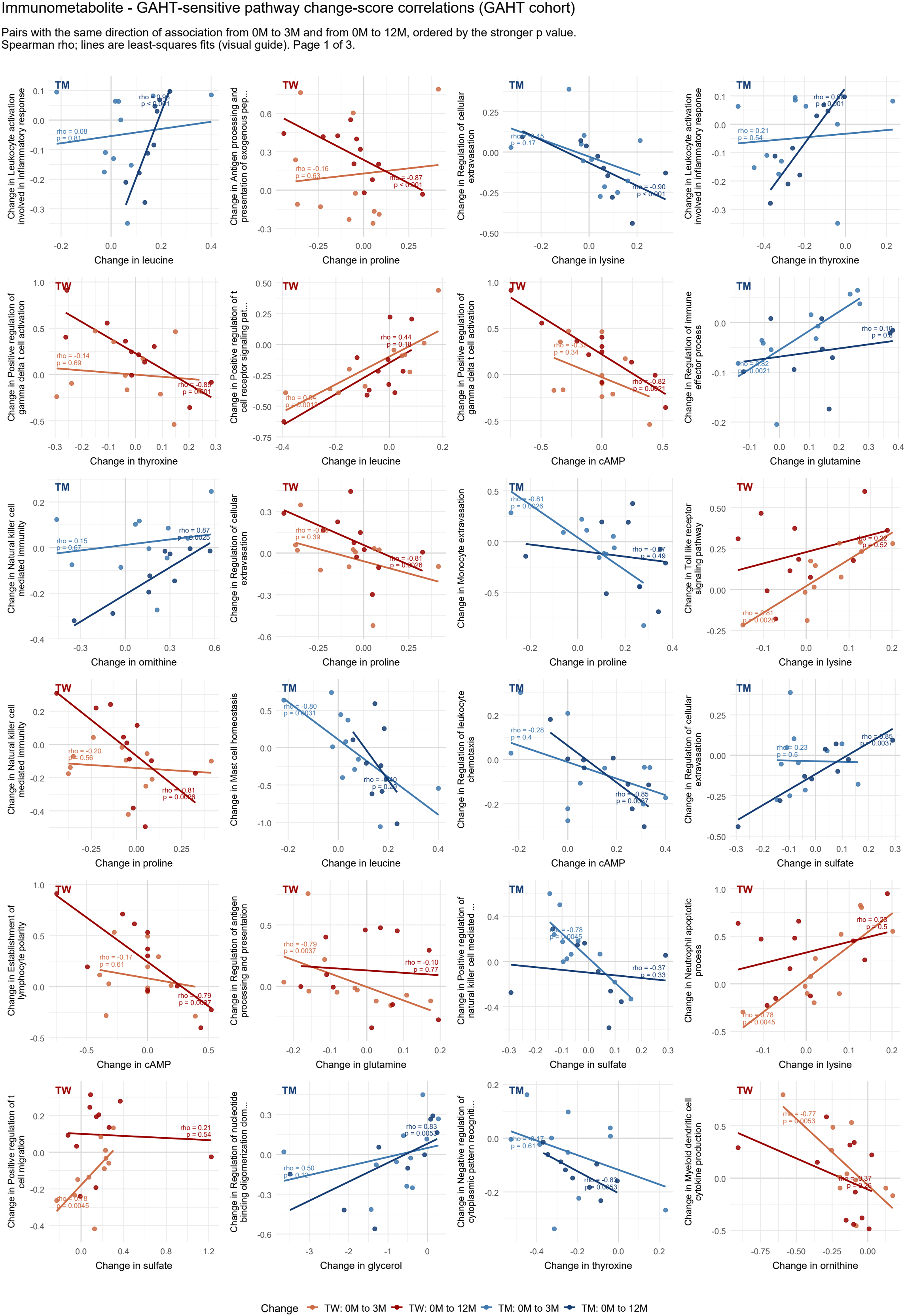

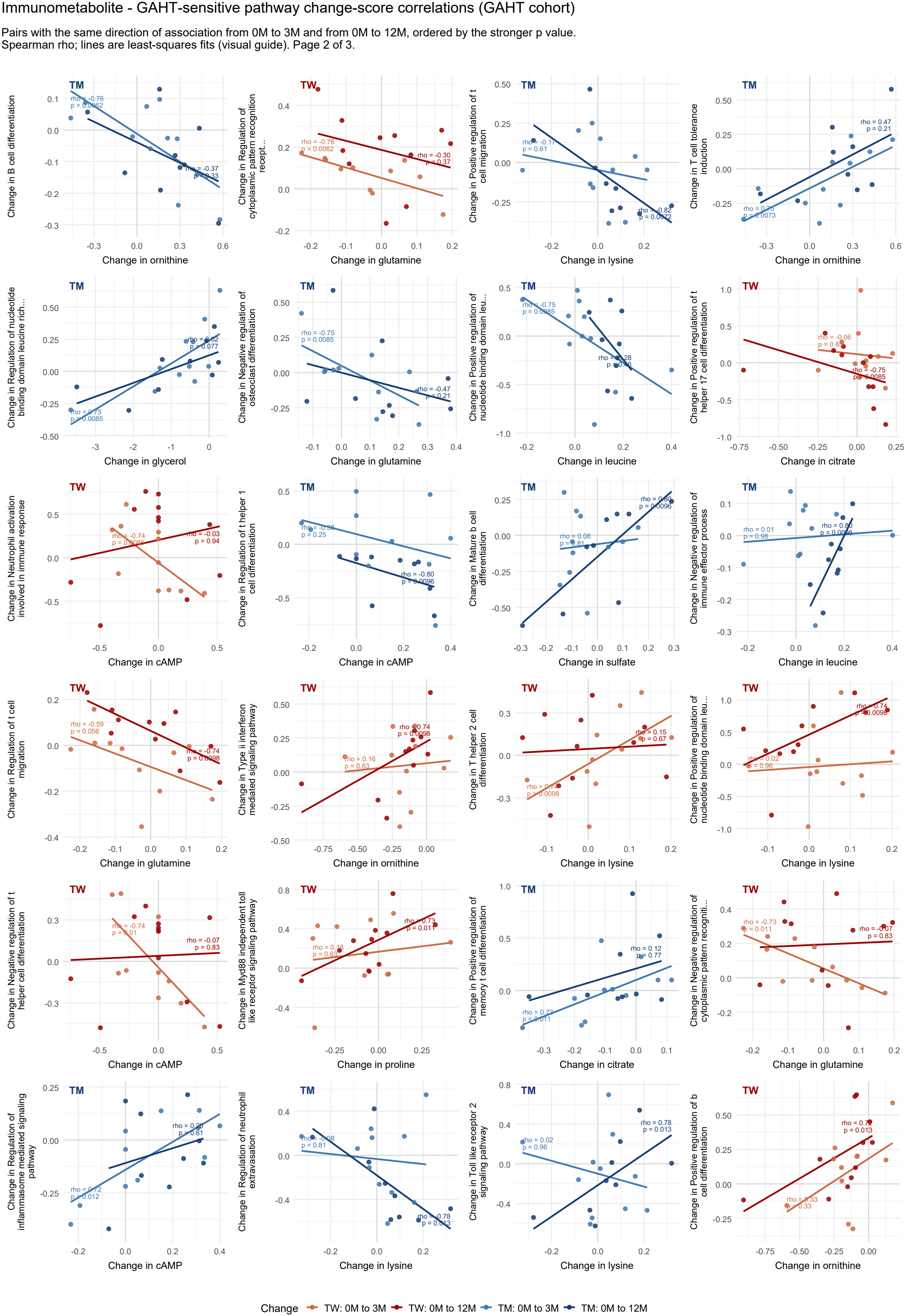

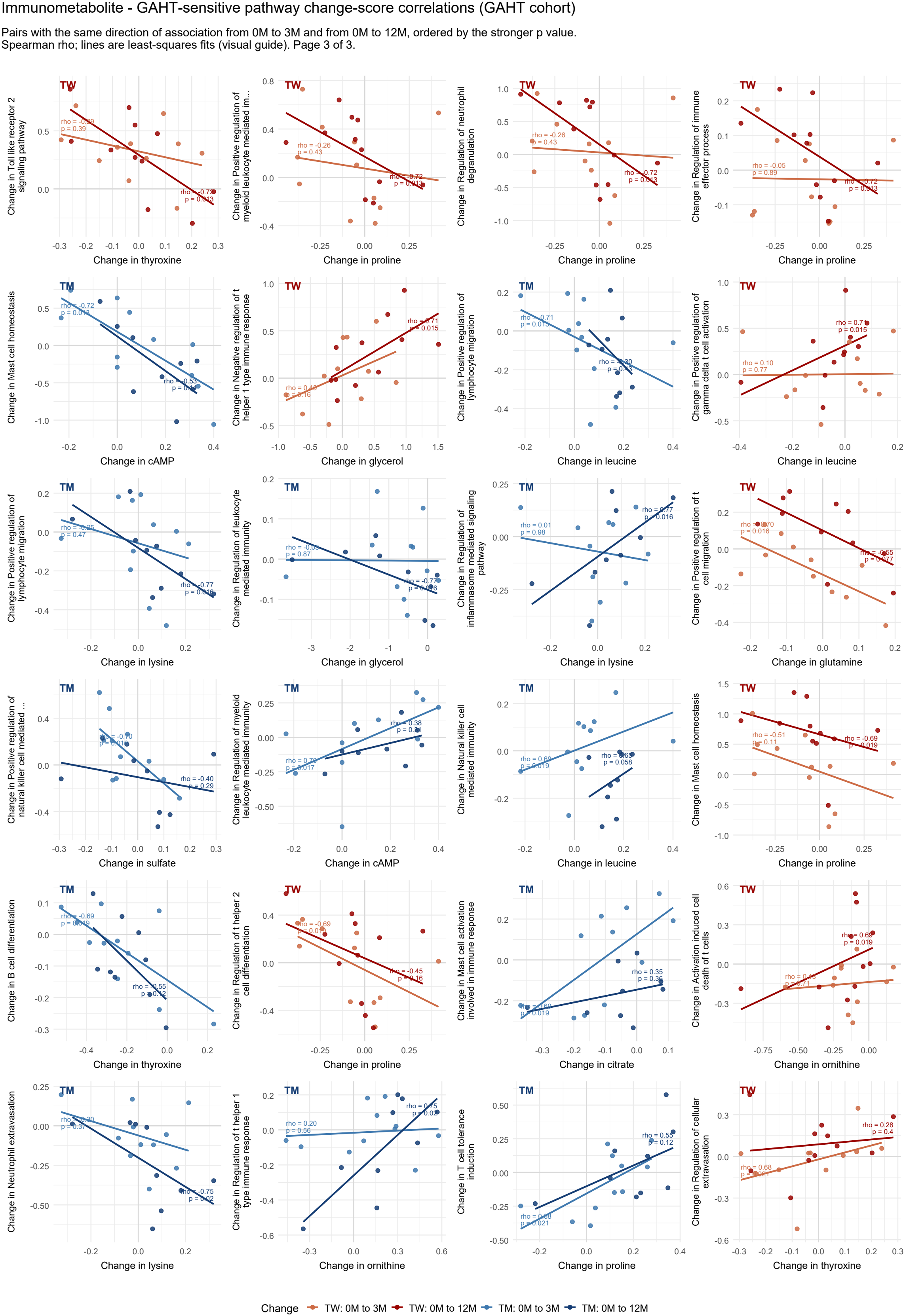

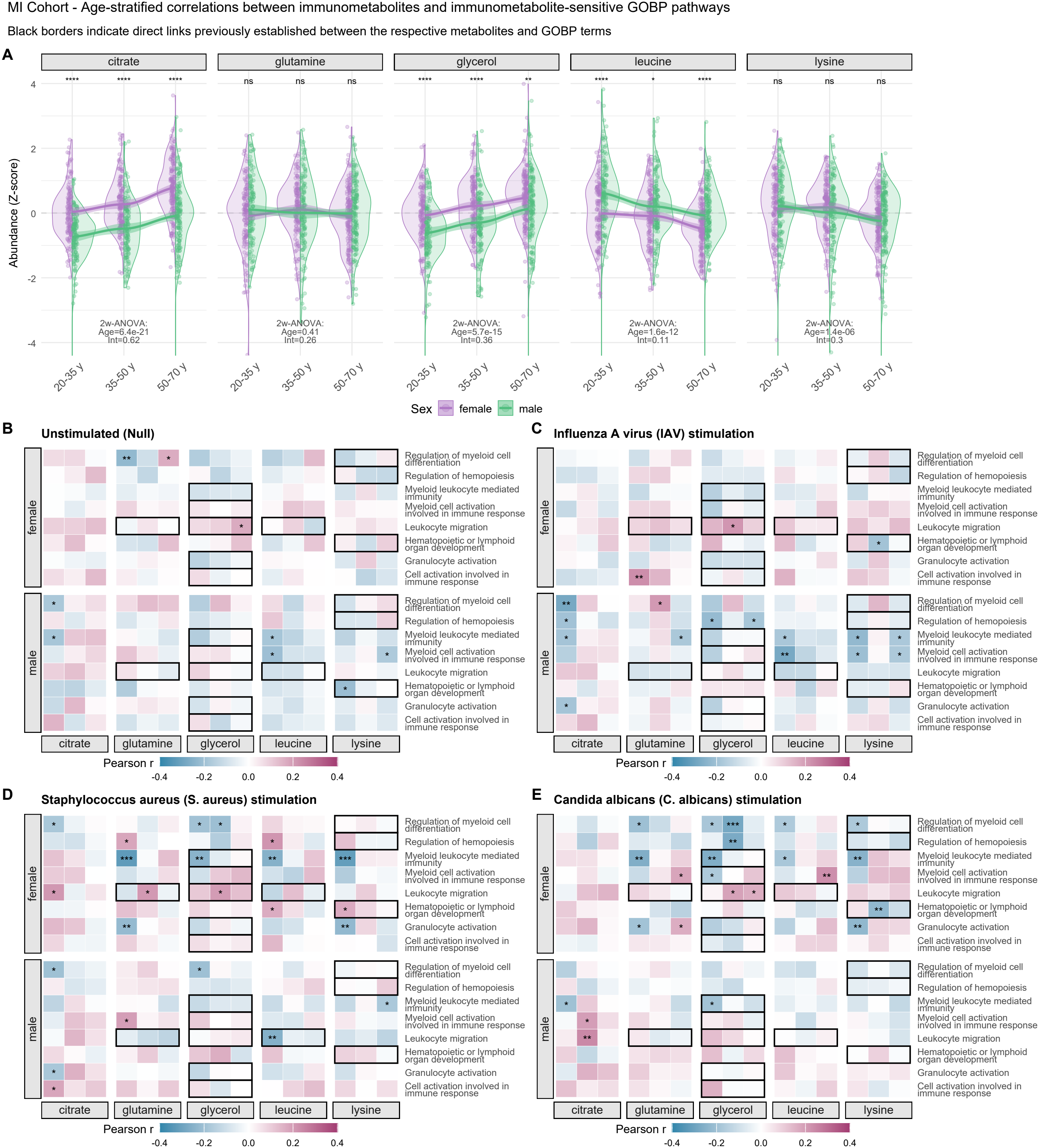

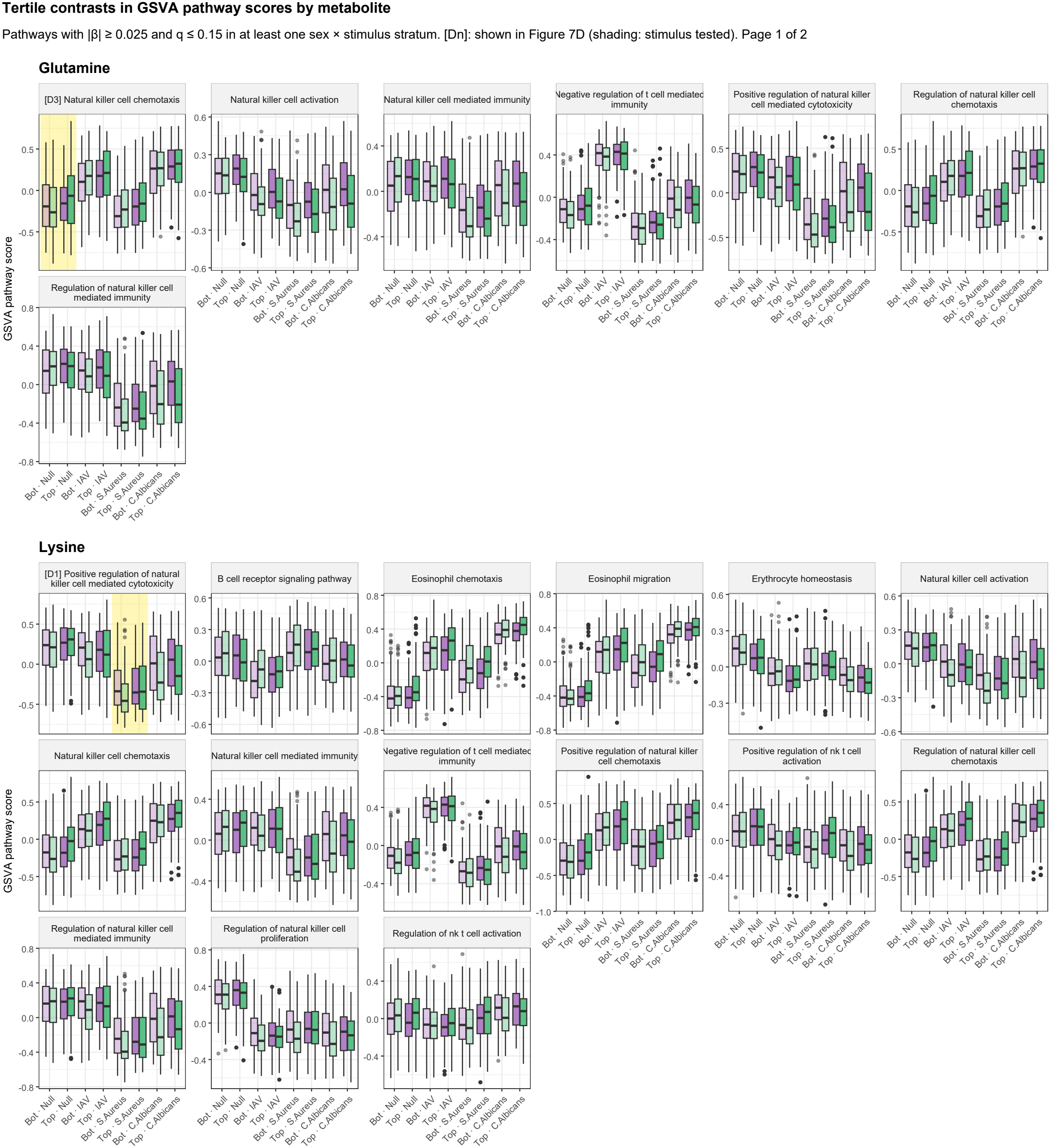

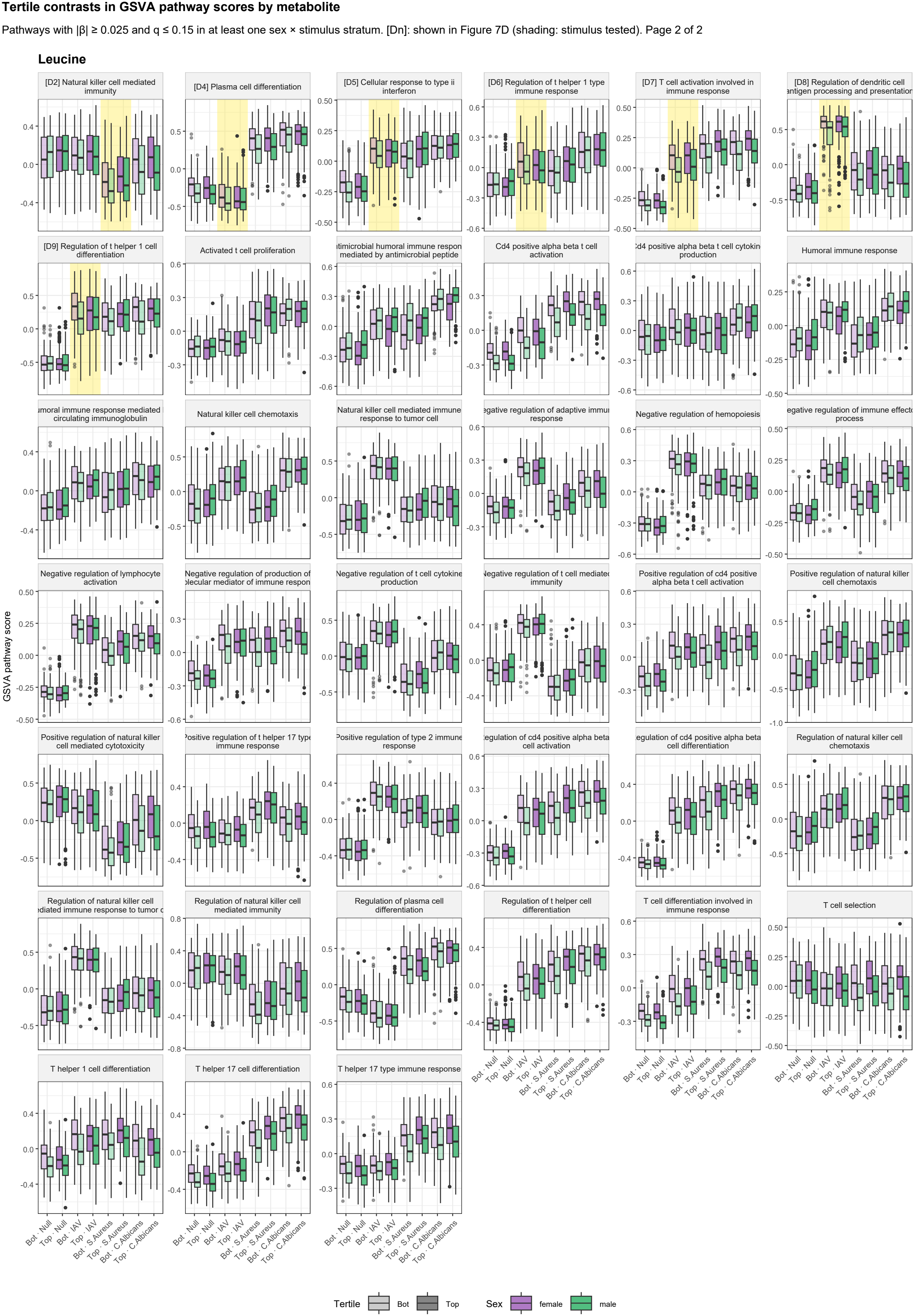

